# Metabolic determinants of insulin clearance within and between individuals: An IMI DIRECT study

**DOI:** 10.64898/2026.12.29.26371609

**Authors:** Carlo Alberto Rossi, Mario Lauria, Giacomo Fantoni, Massimo Faggiani, Robert W. Koivula, Ana Viñuela, Agnete T. Lundgaard, Gwen Kennedy, Jimmy D. Bell, Elizabeth L. Thomas, Rebeca Eriksen, Gary Frost, Søren Brage, Jane Kaye, Joline W. Beulens, Peter Harms, Monika Hollander, Femke Rutters, Markku Laakso, Tue H. Hansen, Angus G. Jones, Andrew T. Hattersley, Alison Heggie, Ulrik Plesner Jacobsen, Piotr Jaroslaw Chmura, Troels Siggaard, Timothy J. McDonald, Tarja Kokkola, Ian M. Forgie, Giuseppe N. Giordano, Søren Brunak, Imre Pavo, Hartmut Ruetten, Emmanouil Dermitzakis, Oluf Pedersen, Jochen M. Schwenk, Jerzy Adamski, Mark Walker, Paul W. Franks, Ewan R. Pearson, Luca Marchetti, Andrea Mari, Roberto Bizzotto, the IMI DIRECT Consortium

**Affiliations:** Institute of Neuroscience (IN), National Research Council of Italy (CNR), Padua, Italy; Department of Cellular, Computational and Integrative Biology (CIBIO), University of Trento, Trento, Italy; Department of Mathematics, University of Trento, Trento, Italy; Fondazione The Microsoft Research – University of Trento Centre for Computational and Systems Biology (COSBI), Rovereto (TN), Italy; Genetic and Molecular Epidemiology Unit, Lund University Diabetes Centre, Department of Clinical Sciences, CRC, Lund University, SUS, Malmö, Sweden; Oxford Centre for Diabetes, Endocrinology and Metabolism, Radcliffe Department of Medicine, University of Oxford, Oxford, United Kingdom; Population Health & Genomics, School of Medicine, University of Dundee, Dundee, United Kingdom; Novo Nordisk Foundation Center for Protein Research, University of Copenhagen, Copenhagen, Denmark; Section for Bioinformatics, Department of Health Technology, Technical University of Denmark, Kongens Lyngby, Denmark; Immunoassay Biomarker Core Laboratory, School of Medicine, Ninewells Hospital, Dundee, United Kingdom; Research Centre for Optimal Health, Department of Life Sciences, University of Westminster, London, United Kingdom; Section for Nutrition Research, Faculty of Medicine, Imperial College London, London, United Kingdom; IMS Epidemiology, University of Cambridge, Cambridge, United Kingdom; Centre for Health, Law and Emerging Technologies (HeLEX), Faculty of Law, University of Oxford, Oxford, United Kingdom; Centre for Health, Law and Emerging Technologies (HeLEX), Melbourne Law School, University of Melbourne, Carlton, Victoria, Australia; Department of Epidemiology and Data Science, Amsterdam UMC, Amsterdam, The Netherlands; Institute of Clinical Medicine, Internal Medicine, University of Eastern Finland, Kuopio, Finland; Novo Nordisk Foundation Center for Basic Metabolic Research, Faculty of Health and Medical Sciences, University of Copenhagen, Copenhagen, Denmark; Institute of Clinical and Biological Sciences, University of Exeter Medical School, Exeter, United Kingdom; Diabetes Service, Raigmore Hospital, Inverness, United Kingdom; Department of Public Health, University of Copenhagen, Copenhagen, Denmark; Blood Sciences, Royal Devon and Exeter NHS Foundation Trust, Exeter, United Kingdom; Eli Lilly Regional Operations GmbH, Vienna, Austria; Boehringer Ingelheim Pharma GmbH & Co. KG, Ingelheim, Germany; Department of Genetic Medicine and Development, University of Geneva Medical School, Geneva, Switzerland; Science for Life Laboratory, Department of Protein Science, KTH Royal Institute of Technology, Solna, Sweden; Institute of Experimental Genetics, Helmholtz Zentrum München, Neuherberg, Germany; Translational and Clinical Research Institute, Faculty of Medical Sciences, Newcastle University, Newcastle, United Kingdom; Members and affiliations are listed in Supplementary Material

**Keywords:** Insulin clearance, Insulin resistance, Glycemic deterioration, Beta-cell function, Insulin secretion, Type 2 diabetes, Longitudinal study

## Abstract

**Background:** Insulin clearance (CLI) has been characterized almost exclusively between individuals. We asked whether within-person changes in insulin resistance, β-cell function, insulin secretion, adiposity, and glycemia are independently associated with concurrent changes in oral (CLIo) and fasting (CLIb) CLI, and whether the same holds between individuals.

**Methods:** In 2,526 adults of the IMI DIRECT cohorts (T2D, newly diagnosed type 2 diabetes; ND, non-diabetic at risk of T2D), over three visits in 3-4 years, CLI and the test-derived variables were obtained by modeling oral glucose tolerance (ND) and mixed-meal (T2D) tests. Within-person changes in CLI were regressed on concurrent changes in candidate determinants by stepwise backward selection in mixed-effects models, then repeated cross-sectionally, with the same and newly selected determinants.

**Results:** CLIo and CLIb declined with increasing insulin resistance (standardized β -0.35, - 0.16) and BMI (-0.11, -0.12), and with falling β-cell glucose sensitivity (0.05, 0.05) and potentiation (0.05, 0.10). They rose with decreasing fasting (-0.15, -0.22) and, for CLIo, incremental (-0.13) insulin secretion rate, deteriorating glycemic control (incremental glucose: 0.18, 0.13), and T2D status (0.13 for CLIb). The cross-sectional analysis confirmed these directions, additionally selecting age and sex.

**Conclusions:** Within individuals, not only across them, CLI moves against the hyperglycemia caused by insulin resistance and β-cell dysfunction. Instead, it amplifies the effects of a fall in secretion independent of β-cell function, and it independently increases with worsening glycemia and T2D, whether through unmeasured mechanisms or glycemia itself. CLI therefore both opposes and sustains glycemic deterioration, with and without T2D.

## 1. Introduction

Insulin clearance (CLI) is a key determinant of systemic insulin exposure and is increasingly recognized as having a role in the pathophysiology of type 2 diabetes (T2D) [1].

Endogenous CLI represents the ratio between insulin secretion rate derived from C-peptide deconvolution and circulating levels of insulin, thus being a modulator of insulin concentration. Cross-sectionally, CLI is consistently reduced in association with insulin resistance, commonly interpreted as an adaptive response preserving glucose utilization in insulin target tissues. This association persists at matched insulin secretion rates and is thus not merely saturation of insulin removal with insulin resistance-related hypersecretion [2]. CLI reduction has also been reported with β-cell dysfunction, a second potentially adaptive response [2]. Independently of both, however, glycemia or T2D status are positive cross-sectional correlates of CLI [2]: higher glycemia and T2D are associated with higher CLI, implying an unfavorable effect on glucose tolerance.

This unfavorable pattern may also hold longitudinally, at least in T2D, where an independent increase in CLI over time associated with glycemic deterioration has been observed [3]. That analysis, however, accounted for concurrent changes in β-cell function but not in insulin secretion rate, which declines as T2D progresses and can itself raise CLI through desaturation [1,2,4]. Longitudinal evidence is otherwise scarce, resting on baseline predictors of CLI trajectories rather than concurrent within-person changes, and considering adiposity but not the independent effects of insulin sensitivity, β-cell function and insulin secretion rate [5]. Whether CLI’s relationships with glycemia, T2D status, insulin resistance, and β-cell dysfunction hold within individuals with and without T2D, and equally for CLI in fasting conditions and after oral glucose ingestion, is unknown. The study of these mechanisms is of considerable relevance for strategies aimed at preventing or delaying glycemic deterioration by modulating CLI.

Here, we used data from the DIRECT study [6,7] in individuals with and without T2D, who underwent metabolic assessment in three visits over three to four years. The within-person changes were examined to assess the longitudinal metabolic determinants of oral and fasting CLI, including glycemia, adiposity, age, sex, and measures of insulin sensitivity, β-cell function, and insulin secretion rate derived from an oral glucose tolerance test (OGTT) or a meal test. This analysis allowed us to test whether the metabolic determinants previously identified cross-sectionally also govern within-person longitudinal changes in CLI. A cross-sectional analysis in the same participants was included as a replication in this cohort and as a matched reference for the longitudinal estimates.

## 2. Materials and Methods

### 2.1. Study protocol

Adults of Northern European ancestry were studied within the multicenter, prospective IMI DIRECT study [6,7]. Two cohorts were included: non-diabetic (ND) participants at risk of T2D (N = 2233) and individuals with newly diagnosed T2D, treated at baseline with lifestyle intervention or metformin (N = 750). Participants underwent metabolic assessment at baseline, at 18 and at 48 (36 in T2D) months. Seven participants receiving insulin therapy at any follow-up visit were excluded.

Approval for the study protocol was obtained from each regional research ethics review board separately: the Regional Ethical Review Board in Lund, Sweden (ref. 20130312105459927); the Regional Committee on Health Research Ethics for the Capital Region of Denmark (refs. H-1-2012-166 and H-1-2012-100); the Medical Ethics Committee of VU University Medical Center (now Amsterdam UMC, location VUmc), Amsterdam, the Netherlands (ref. NL40099.029.12); and the UK National Research Ethics Service (NRES) Committee North East – Newcastle & North Tyneside, for the centres in Newcastle, Dundee and Exeter (REC ref. 12/NE/0132). All participants gave written informed consent at enrolment, and the study followed the principles of the Declaration of Helsinki.

### 2.2. Collected data

Two-hour oral glucose tolerance tests (ND cohort) and mixed-meal tolerance tests (MMTT, T2D cohort) were performed at every visit. From insulin secretion rate (ISR), derived from C-peptide deconvolution [8] during the OGTT/MMTT, fasting and incremental area under the curve (AUC) values were calculated (ISRb and ISRi, respectively). Endogenous fasting CLI (CLIb) was computed as the ratio of ISRb to fasting insulin; endogenous oral CLI (CLIo) as the ratio of ISR and insulin AUCs.

β-cell function was assessed by OGTT/MMTT modeling [9] and characterized by: glucose sensitivity (GS), the slope of the ISR-glucose dose-response; standardized ISR, the dose-response ISR at 5.6 (ND) or 7 (T2D) mmol/L glucose; rate sensitivity (RS), quantifying early secretion; potentiation factor ratio (PFR), the end-to-start ratio of potentiation during the test; and standardized ISR in fasting conditions (ISRstdb), the product of standardized ISR and fasting potentiation.

A robust insulin resistance (IR) index was calculated as the opposite of the first principal component of OGIS [10] and Stumvoll index [11], explaining 89% of their combined variance. The index was thus positive for relative insulin resistant states.

We also collected age, sex, body mass index (BMI) and glycemic control (fasting and incremental glucose, Gb and Gi; HbA1c in T2D).

### 2.3. Longitudinal and cross-sectional determinants of CLI

In the two cohorts combined, we performed a multivariable linear mixed-effects regression of CLIo and CLIb changes via stepwise backward selection on the parameters described above and including a categorical variable for the cohort. For each interval between two consecutive visits, from the first to the second and from the second to the third, each parameter entered the same stepwise selection both as its change and as its inter-visit mean, except age and sex which entered as single values. Inter-visit means were used in place of the values at the beginning of the interval to address regression-to-the-mean issues [12,13], and their collinearity with the corresponding changes was checked (Supplementary Methods).

The selected models were refit separately in the ND and T2D individuals to evaluate the consistency of determinants across cohorts. In T2D, the final models were also refit using HbA1c in place of glucose.

We then performed two cross-sectional analyses, using data from all visits. In the first, we evaluated whether the selected determinants of CLI changes were also associated with CLI cross-sectionally. In the second, we performed a separate stepwise selection, allowing cross-sectional determinants to be selected independently of the longitudinal ones. This model was likewise refit by cohort and, in T2D, using HbA1c in place of glucose.

### 2.4. Statistical analysis details

We applied the Yeo-Johnson power transformation to all parameters except age, BMI, and Gi (Supplementary Methods).

Stepwise backward selection iteratively removed the determinant whose elimination produced the greatest reduction in Akaike Information Criterion; selection then continued until all remaining coefficients reached p < 0.01. Because the final p values are conditional on the selection path, they are not nominal error rates, and model stability was assessed by cross-validation as described below.

A variable specifying the interval or visit was forced into every longitudinal or cross-sectional model, respectively. The cohort variable (ND *vs* T2D) forced into the models accounted for intrinsic cohort differences and for the use of different tests (OGTT *vs* MMTT). For this reason, interactions of the cohort variable with the OGTT/MMTT-derived parameters were also included, and each parameter entered and left the model together with its interaction, so that selection compared the model containing both terms with the model containing neither.

Marginal (fixed-effects) R² values are incremental with respect to models including only the interval or visit variable and the individual random effect.

Standardized coefficients of continuous determinants are expressed per one standard deviation of the determinant and in standard deviations of the outcome. Coefficients of sex and cohort are half the difference in the outcome between the two groups, whether standardized or not; when standardized, this makes them approximately comparable with those of continuous determinants [14]. The coefficient of a determinant that interacts with cohort is the mean of its associations in the two cohorts, and the interaction term is half the difference between them.

### 2.5. Validation of analysis outcomes

Model stability was assessed via repeated 10-fold stratified cross-validation (5 repeats), yielding the selection frequency of each determinant and cross-validated R^2^ values.

Final models were also refitted as logistic regressions for membership in the lowest versus highest tertile of CLI, to assess robustness to the distributional assumptions of the continuous models.

Full details of the analyses described above are in the Supplementary Methods, with the estimation methods and the software. They also describe the removal of each determinant in turn, which tests whether another determinant absorbs or suppresses an association, and the assessment of collinearity between each determinant’s interval change and its inter-visit mean.

## 3. Results

### 3.1. Characteristics of the cohorts

The analysis included 1904 ND and 622 T2D individuals. On average, ND and T2D showed the typical differences in the metabolic parameters, and both CLI indices were lower in T2D (Table 1). Over follow-up, glycemic control deteriorated and insulin resistance increased in both cohorts, while BMI and both CLI indices were similar at the first and last visit: CLI thus changed within individuals without an overall change in either cohort.

**Table 1:** Participant characteristics in the non-diabetic and T2D cohorts, at all visits.

| **Parameter** | **Cohort** | **Month 0** | **Month 18** | **Month 48/36** |
|---|---|---|---|---|
| Subjects (N) | Non-diabetic | 1904 | 1904 | 1639 |
|  | T2D | 622 | 622 | 466 |
| Glucose tolerance class (N) |  |  |  |  |
| NGR | Non-diabetic | 1357 | 1262 | 872 |
| IFG or IGT | Non-diabetic | 547 | 587 | 652 |
| T2D | Non-diabetic | 0 | 55 | 115 |
| Age (y) | Non-diabetic | 62 ± 6 | - |  |
|  | T2D | 62 ± 8 | - |  |
| Female sex (%) | Non-diabetic | 21.9 | 21.9 | 19.3 |
|  | T2D | 39.9 | 39.9 | 38.6 |
| BMI (kg/m<sup>2</sup>) | Non-diabetic | 27.9 ± 3.9 | 27.9 ± 3.9 | 27.9 ± 4.0 |
|  | T2D | 30.3 ± 4.9 | 30.5 ± 5.1 | 30.5 ± 5.0 |
| CLIo (L·min<sup>-1</sup>·m<sup>-2</sup>) | Non-diabetic | 1.34 ± 0.42 | 1.18 ± 0.38 | 1.27 ± 0.41 |
|  | T2D | 0.93 ± 0.30 | 0.90 ± 0.27 | 0.94 ± 0.29 |
| CLIb (L·min<sup>-1</sup>·m<sup>-2</sup>) | Non-diabetic | 2.09 ± 0.71 | 1.90 ± 0.69 | 2.01 ± 0.69 |
|  | T2D | 1.60 ± 1.04 | 1.46 ± 0.49 | 1.51 ± 0.54 |
| Gb (mmol/L) | Non-diabetic | 5.7 ± 0.5 | 5.8 ± 0.6 | 6.0 ± 0.6 |
|  | T2D | 7.1 ± 1.4 | 7.7 ± 1.8 | 7.9 ± 1.9 |
| 2-h glucose (mmol/L) | Non-diabetic | 5.9 ± 1.6 | 6.1 ± 1.7 | 6.5 ± 2.0 |
|  | T2D | 8.6 ± 2.9 | 9.5 ± 3.3 | 9.8 ± 3.4 |
| Gi (mmol/L) | Non-diabetic | 2.1 ± 1.3 | 2.1 ± 1.3 | 2.4 ± 1.5 |
|  | T2D | 2.2 ± 1.2 | 2.4 ± 1.3 | 2.5 ± 1.3 |
| Fasting insulin (pmol/L) | Non-diabetic | 52.2 (31.5–75.3) | 54.3 (34.2–83.7) | 57.3 (36.3–82.1) |
|  | T2D | 84.9 (58.4–131.3) | 98.7 (64.8–144.9) | 96.0 (64.4–150.6) |
| Mean insulin (pmol/L) | Non-diabetic | 312.5 (214.6–465.5) | 344.6 (229.8–537.4) | 353.4 (239.7–537.0) |
|  | T2D | 386.1 (267.2–568.3) | 416.7 (286.0–591.7) | 391.8 (274.7–592.0) |
| Oral glucose insulin sensitivity (mL·min<sup>-1</sup>·m<sup>-2</sup>) | Non-diabetic | 379.4 ± 58.5 | 368.4 ± 60.0 | 354.8 ± 59.8 |
|  | T2D | 299.9 ± 72.0 | 277.7 ± 53.7 | 275.9 ± 53.2 |
| Stumvoll’s insulin sensitivity (mL·min<sup>-1</sup>·kg<sup>-1</sup>) | Non-diabetic | 8.3 (6.8–9.4) | 8.2 (6.4–9.4) | 7.9 (6.0–9.2) |
|  | T2D | 5.8 (4.1–7.6) | 5.4 (3.8–7.2) | 5.5 (3.7–7.0) |
| IR (dimensionless) | Non-diabetic | -0.5 ± 1.1 | -0.4 ± 1.2 | -0.1 ± 1.2 |
|  | T2D | 0.8 ± 1.2 | 1.1 ± 1.1 | 1.2 ± 1.1 |
| ISRb (pmol·min<sup>-1</sup>·m<sup>-2</sup>) | Non-diabetic | 105 ± 39 | 103 ± 40 | 113 ± 46 |
|  | T2D | 136 ± 48 | 145 ± 52 | 149 ± 54 |
| ISRi (nmol·m<sup>-2</sup>) | Non-diabetic | 39 ± 14 | 38 ± 16 | 42 ± 15 |
|  | T2D | 27 ± 12 | 28 ± 11 | 27 ± 11 |
| GS (pmol·min<sup>-1</sup>·m<sup>-2</sup>·(mmol/L)<sup>-1</sup>) | Non-diabetic | 101 (74–137) | 97 (71–132) | 101 (76–137) |
|  | T2D | 71 (49–103) | 67 (44–102) | 62 (39–97) |
| ISRstdb (pmol·min<sup>-1</sup>·m<sup>-2</sup>) | Non-diabetic | 106 ± 54 | 99 ± 48 | 94 ± 49 |
|  | T2D | 154 ± 120 | 133 ± 83 | 136 ± 87 |
| PFR (dimensionless) | Non-diabetic | 1.8 ± 0.6 | 1.8 ± 0.7 | 1.9 ± 0.7 |
|  | T2D | 1.4 ± 0.6 | 1.4 ± 0.5 | 1.4 ± 0.5 |
| RS (pmol·m<sup>-2</sup>·(mmol/L)<sup>-1</sup>) | Non-diabetic | 799 (452–1237) | 699 (379–1112) | 757 (439–1109) |
|  | T2D | 912 (393–1556) | 879 (460–1510) | 804 (420–1399) |

Continuous values are reported as mean ± standard deviation or median (IQR).
NGR: normal glucose regulation, i.e., not IFG and not IGT; IFG: impaired fasting glucose; IGT: impaired glucose tolerance; CLIo: oral insulin clearance; CLIb: fasting insulin clearance; Gb: fasting glucose; Gi: incremental glucose; IR: insulin resistance, derived from OGIS and Stumvoll index; ISRb: fasting insulin secretion rate; ISRi: incremental insulin secretion rate; ISRstdb: standardized insulin secretion rate at fasting; GS: β-cell glucose sensitivity; PFR: β-cell potentiation factor ratio; RS: β-cell rate sensitivity.

### 3.2. Longitudinal determinants of CLI

Figure 1A shows the results of the regression model of longitudinal CLI changes as standardized coefficients of the determinants selected by stepwise backward selection (N = 2526, 4549 observations). Figure 2 reports the coefficients in their original units. IR, ISRb, and ISRi were the strongest determinants, with standardized coefficients between -0.13 and -0.35, acting in the same direction: CLI fell as either rose. Their contribution differed between the two CLI indices: for CLIo the incremental R² was 0.07 for IR against 0.02 for ISRb and ISRi together, and for CLIb 0.04 for ISRb against 0.02 for IR. An increase in BMI was independently associated with a fall in CLI. BMI was also the only determinant retained as an inter-visit mean, which was positively but weakly associated with the CLIo change.

**Figure 1:**
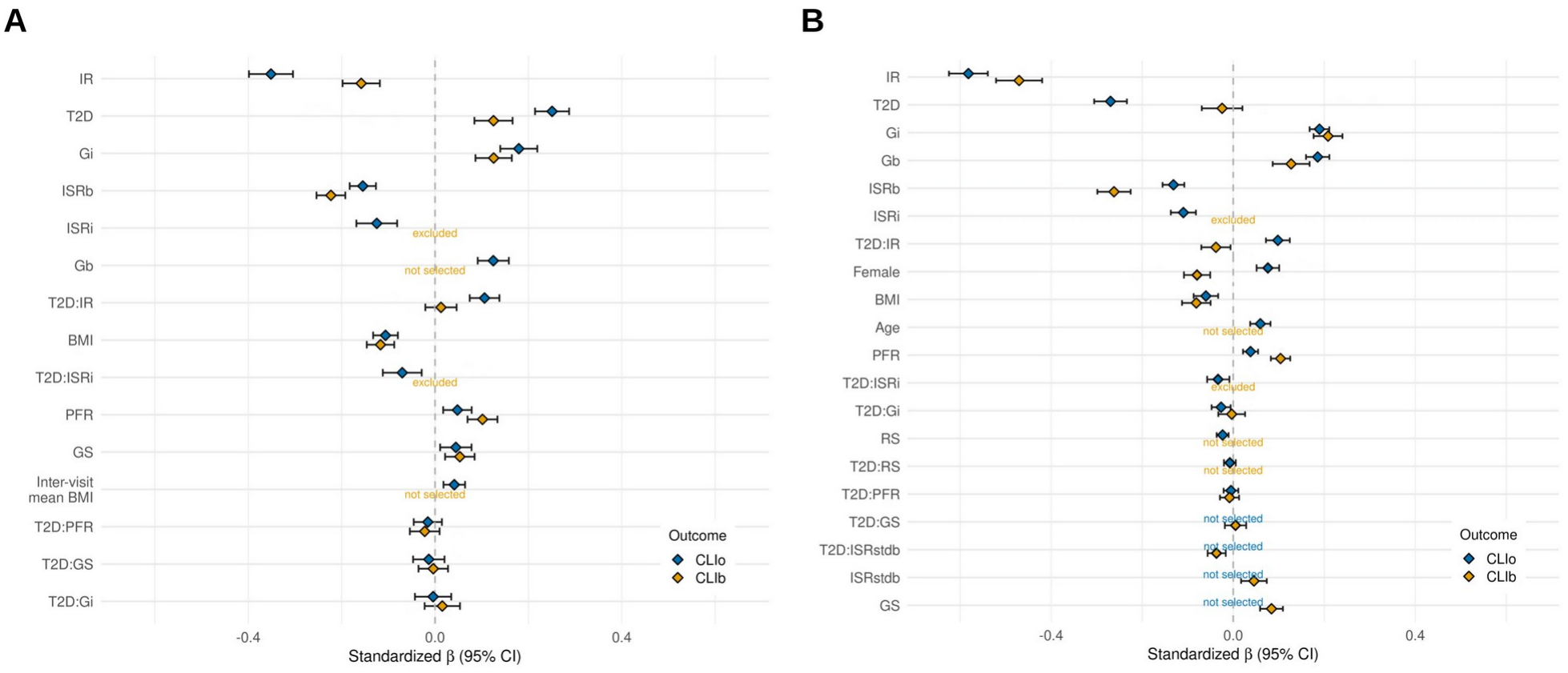
Determinants of oral and fasting insulin clearance (CLI). A. Effects of determinants of longitudinal changes in CLI (N = 2526); changes of parameters are denoted by the parameter name alone, whereas inter-visit means are named explicitly. B. Effects of determinants of cross-sectional CLI values (N = 2526). Interval and visit effects are not shown. BMI: body mass index; CI: confidence interval; CLIb: fasting insulin clearance; CLIo: oral insulin clearance; excluded: variable excluded a priori from the stepwise selection; Female: half the difference between females and males; Gb: fasting glucose; Gi: incremental glucose; GS: β-cell glucose sensitivity; IR: insulin resistance; ISRb: fasting insulin secretion rate; ISRi: incremental insulin secretion rate; ISRstdb: standardized insulin secretion rate at fasting; not selected: variable removed by the stepwise selection; PFR: β-cell potentiation factor ratio; RS: β-cell rate sensitivity; T2D: half the difference between the T2D and non-diabetic cohorts; T2D: “xxx”: half the difference between the effects of parameter “xxx” in the T2D and non-diabetic cohorts, the coefficient of “xxx” itself being the mean of its effects in the two cohorts.

**Figure 2:**
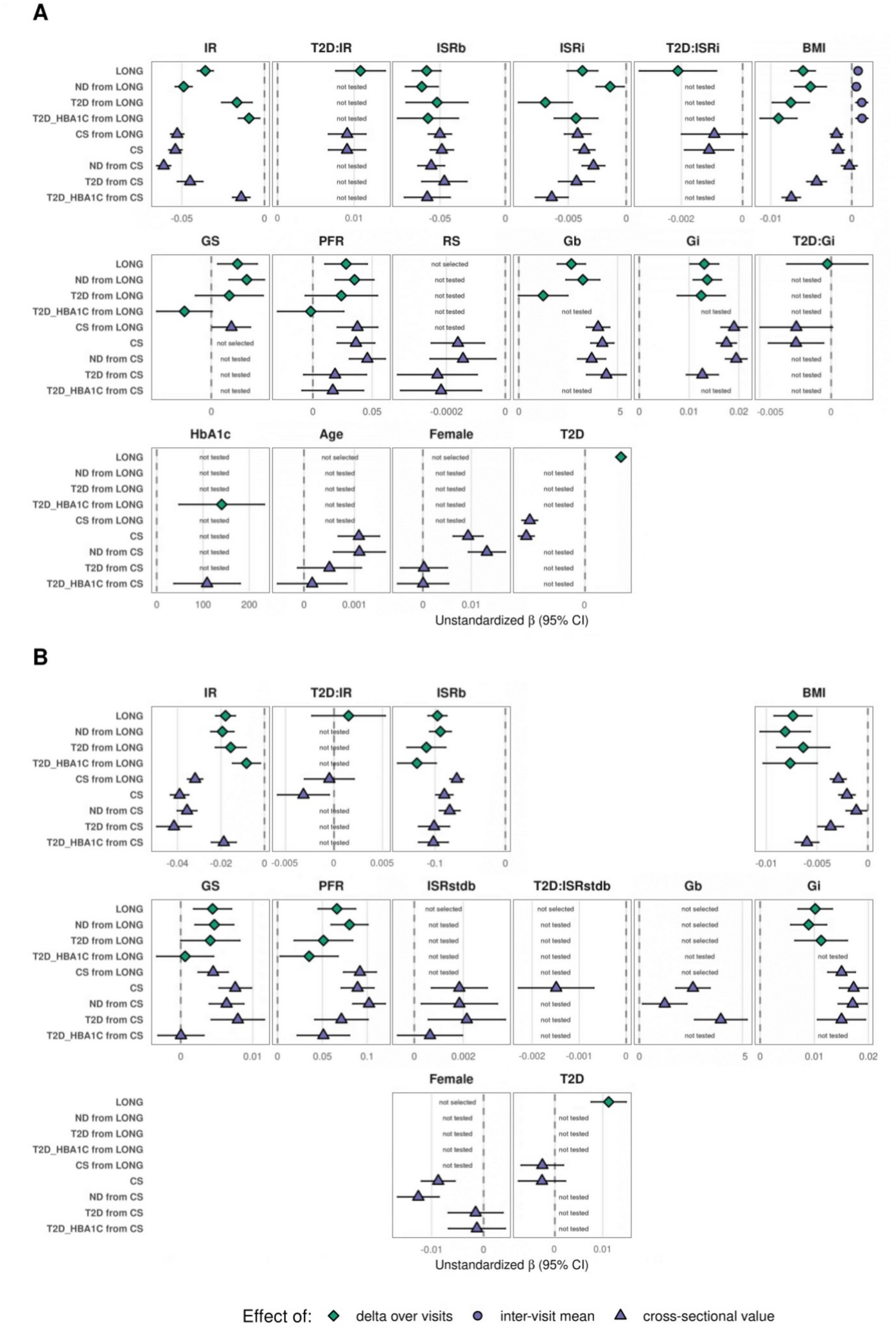
Unstandardized β coefficients of insulin clearance determinants from longitudinal and cross-sectional analyses. A. Determinants of oral insulin clearance. B. Determinants of fasting insulin clearance. For each determinant, different models are shown on different rows: longitudinal model from longitudinal stepwise selection (LONG), LONG model estimated only on ND subjects (ND from LONG), LONG model estimated only on T2D patients (T2D from LONG), LONG model estimated only on T2D patients and replacing Gb and Gi with HbA1c (T2D_HBA1C from LONG), cross-sectional model using determinants from the LONG model (CS from LONG), cross-sectional model from cross-sectional stepwise selection (CS), CS model estimated only on ND subjects (ND from CS), CS model estimated only on T2D patients (T2D from CS), CS model estimated only on T2D patients and replacing Gb and Gi with HbA1c (T2D_HBA1C from CS). Symbols distinguish the effect of the change over visits, that of the inter-visit mean, and that of the cross-sectional value. Both CLI indices and the continuous determinants other than age, BMI, and Gi were Yeo-Johnson transformed before analysis, so the coefficients do not refer to the original units. Of note, coefficients can only be compared within each determinant. BMI: body mass index; CI: confidence interval; Female: half the difference between females and males; Gb: fasting glucose; Gi: incremental glucose; GS: β-cell glucose sensitivity; IR: insulin resistance; ISRb: fasting insulin secretion rate; ISRi: incremental insulin secretion rate; ISRstdb: standardized insulin secretion rate at fasting; ND: non-diabetic; not selected: variable removed by the stepwise selection; not tested: determinant absent from the model from which the given model derives; PFR: β-cell potentiation factor ratio; RS: β-cell rate sensitivity; T2D: half the difference between the T2D and ND cohorts; T2D:“xxx”: half the difference between the effects of parameter “xxx” in the T2D and ND cohorts, the coefficient of “xxx” itself being the mean of its effects in the two cohorts.

CLI fell as both β-cell GS and PFR deteriorated, independent associations in the direction expected from a compensatory response, but weaker than those with IR and ISR. GS had a low selection frequency on cross-validation in the longitudinal CLIo model (Supplementary Results).

CLI independently increased over time with rising Gb and Gi, with standardized coefficients between 0.13 and 0.18. The two determinants together contributed 0.03 and 0.02 to R² for CLIo and CLIb. The positive sign suggests a possible detrimental role of the CLI increase in glycemic deterioration.

Consistently, both indices increased over time in T2D relative to ND, independently of every other determinant. Because CLIb is measured in the fasting state, the increase in CLIb can be ascribed to the cohorts rather than to their different tolerance tests; the increase in CLIo is not interpreted. For CLIb the difference was explained neither by the different sex composition of the cohorts nor by glycemia: sex, the change in Gb, and the mean Gb and Gi over follow-up were all not selected, and forcing them into the model left the cohort coefficient unchanged.

### 3.3. Cross-sectional determinants of CLI

The longitudinal determinant set was re-estimated cross-sectionally on CLI values rather than on CLI changes, and the determinant selection then repeated from scratch as an independent replication (7067 observations). Figures 1B and 2 show the results, which agreed with the longitudinal model in the direction of every determinant that the two designs retained.

Cross-sectionally, IR was more strongly associated with both CLI indices, with standardized coefficients between -0.38 and -0.58. BMI behaved in the opposite way: in the original units, a given increment within an individual accompanied a larger change in CLI than the same difference between individuals (Figure 2). The logistic models accentuated this asymmetry: BMI’s longitudinal associations with both CLI indices were stronger than their linear coefficients implied, more than for any other determinant, while cross-sectionally they were slightly weaker (Figures S1-S2).

Associations with glucose were stronger cross-sectionally, with standardized coefficients between 0.18 and 0.21; an association between CLIb and Gb emerged that the longitudinal selection had not retained.

CLIb did not differ between the cohorts cross-sectionally.

β-cell associations generally held cross-sectionally, still weaker than those with IR, ISR, and glucose, with two further parameters retained (Supplementary Results).

Age and sex were independently associated with CLI only cross-sectionally: CLIo was higher in older individuals and in females, whereas CLIb was higher in males. The age association was among the weakest, whereas the sex one was as large as those with glucose: at the mean Gb of the two cohorts combined, 6.2 mmol/L, the difference in CLIo between females and males matched that associated with a Gb higher by 0.8 mmol/L, and the difference in CLIb that associated with a Gb lower by 1.2 mmol/L

### 3.4. CLI and glycemic deterioration

To explore the independent relation between CLI and glycemic deterioration, we selected in each cohort participants with worse and deteriorating glycemic control (“High”) and those with the opposite pattern (“Low”). The groups were defined by mean Gb and Gi and their slopes during follow-up (Figure 3A). Figure 3B shows CLI adjusted for all determinants other than glucose.

**Figure 3:**
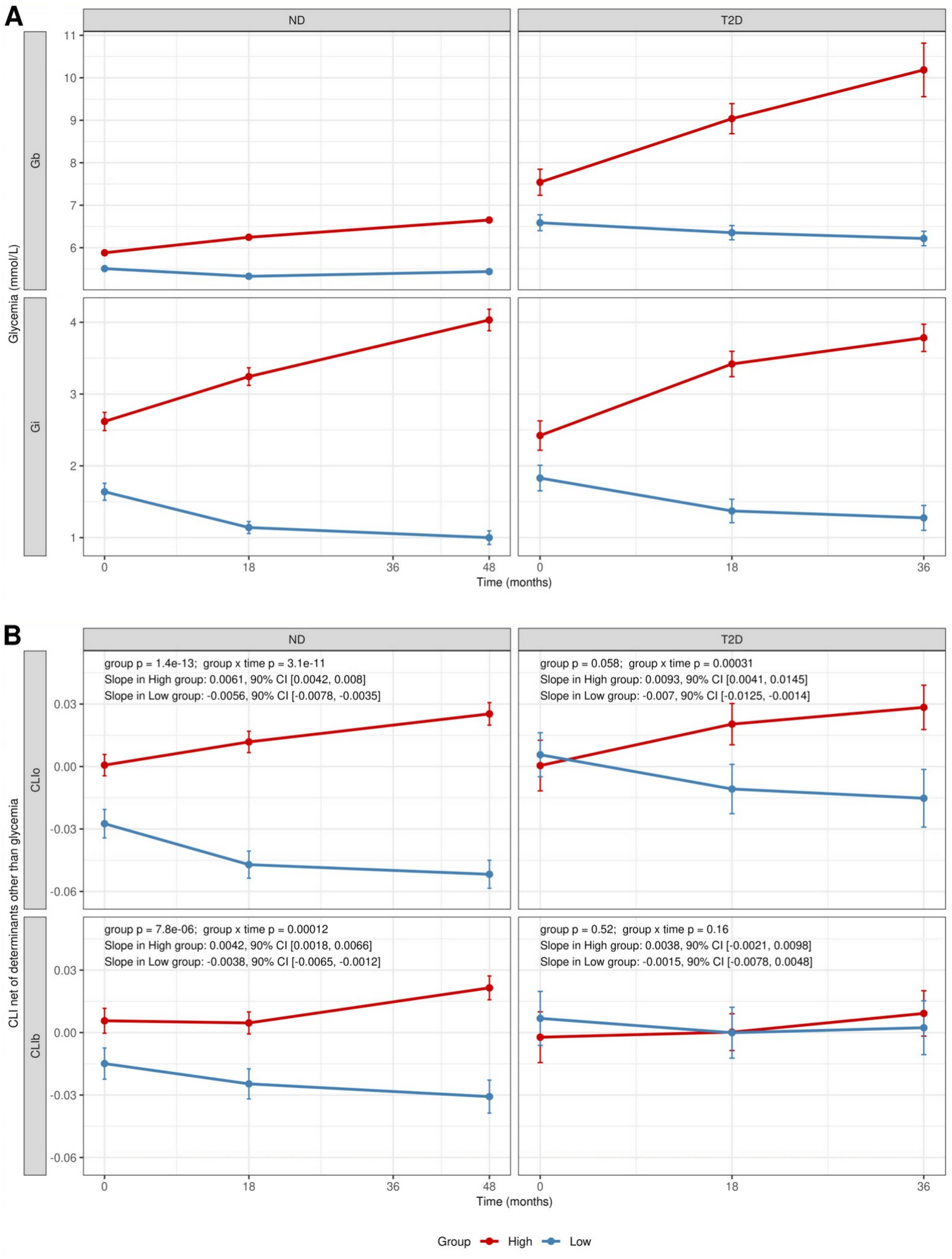
Glycemic trajectories and adjusted insulin clearance (CLI) in individuals with concordantly high or low glycemic level and slope. Within each cohort, individuals contributing all visits were assigned to the “High” group if above the median for all of mean Gb, mean Gi, Gb slope, and Gi slope, and to the “Low” group if below the median for all four. A: Gb and Gi in the two groups. B: CLIo and CLIb, shown as residuals, adjusted for all determinants of the model in Fig. 1 except Gb and Gi. Adjusted CLI was regressed in each cohort on group, time (centered), and their interaction, with a random intercept and slope per individual. Text in each plot of B gives the p values for the group and group×time effects, that is the difference between groups at mid-follow-up and in slope, and each group’s slope with its CI. P values are one-sided and CIs two-sided at 90%, reflecting the pre-specified direction of the hypothesis. Error bars are 90% CIs of the adjusted group means. The groups are defined by the same glycemic variables whose association with CLI is being estimated, and the uncertainty of the adjustment is not carried into this stage. The comparison is therefore descriptive rather than an independent test. N = 187 and 152 in *High* and *Low* from the ND cohort; N = 52 and 46 in *High* and *Low* from the T2D cohort. CI: confidence interval; CLI: insulin clearance; CLIb: fasting insulin clearance; CLIo: oral insulin clearance; Gb: fasting glucose; Gi: incremental glucose.

In ND, the High group had higher mean values of both indices, and the slopes diverged, CLI rising in the High and falling in the Low group. In T2D the mean values did not differ significantly, and only the CLIo slopes diverged.

### 3.5. Between- and within-individual variability of CLI, and model validation

Variability in CLI values was predominantly between-individual: the intraclass correlation was 0.78 for CLIo (95% CI 0.77-0.79) and 0.68 for CLIb (0.67-0.70). Variability in CLI change between visits was almost entirely within-individual: the intraclass correlation was zero. CLI is therefore largely a stable characteristic of the individual, whereas its changes over time are not.

In both designs, the association of glycemia with CLI reversed in sign once insulin resistance was accounted for: before that adjustment, deteriorating glucose control accompanied a fall in CLI rather than a rise (Table S1).

Cross-validated R² was higher cross-sectionally than longitudinally for both indices (Figures S3-S6).

Re-estimating the models in each cohort retained the associations with glycemia in both, implying they are not specific to one tolerance test; several β-cell associations lost significance in the T2D cohort alone, but this cohort was the smaller of the two and no cohort interaction was significant (Supplementary Results).

When HbA1c replaced Gb and Gi in the T2D analyses, the HbA1c association with CLIo was smaller, that with CLIb disappeared, and R² was slightly lower (Figures S3-S6).

Logistic versions of all models agreed with the linear ones in the coefficient signs and, BMI apart, in coefficient magnitude once rescaled (Figures S1-S2).

The Supplementary Results report in full how the associations are redistributed when each determinant is removed in turn, the models refit in each cohort, and the cross-validation selection frequencies, and show that neither the collinearity between interval changes and inter-visit means nor the Yeo-Johnson transformation changed the associations reported here.

## 4. Discussion

In individuals with and without T2D, oral and fasting endogenous CLI decreased over time with worsening insulin sensitivity and β-cell function, but independently increased with worsening glycemic control and T2D status, extending to within-person changes a pattern we had established only between individuals [2]. Adiposity and ISR were further longitudinal determinants, age and sex cross-sectional ones. Rising clearance had been found among the determinants of glycemic deterioration in the T2D cohort of this study [3]; the present results show that the relation holds once the decline in ISR is accounted for, and in individuals without T2D as well.

### 4.1. Compensatory and amplifying directions of CLI

Higher CLI means less circulating insulin, thus more glucose. Since CLI determinants may themselves directly affect glucose levels, the direction in which CLI moves relative to each determinant decides whether it opposes that determinant’s effect on glucose, amplifies it, or neither. Compensation and amplification here describe that direction, not an established causal role. Insulin resistance and β-cell dysfunction raise glucose by routes of their own, and were accompanied by falling CLI, hence by higher insulin: CLI acted against glycemic deterioration, a compensatory movement. ISR and CLI moved in opposite directions, independently of the other determinants, so their effects on insulin sum rather than cancel: an amplifying movement, aiding glucose control while ISR rises and opposing it once ISR falls, the two phases of the natural history of T2D [15]. Age, sex and, once insulin resistance is held constant, adiposity affect glucose levels through CLI (because less insulin means more glucose, and vice versa), so neither compensation nor amplification applies. Glycemia was positively associated with CLI independently of all of these. This implies unidentified mechanisms that, on balance, increase both CLI and glycemia, or decrease both. Compensatory ones may be among them, but cannot predominate; the rest may amplify their own glycemic effect, as ISR does, act on glucose only through CLI, as age and sex do, or consist in a direct effect of glycemia itself on CLI. Therefore, among the determinants we modeled, CLI does not move in a compensatory direction only; among those we did not model, it does not move in that direction, on balance.

### 4.2. CLI and glycemia

In our longitudinal CLI models, the glycemic term amounts to roughly 10% of the explained variance. Since the identified association is a net quantity, compensatory contributions could offset a larger direct effect of glycemia. Hyperfiltration is one candidate for that effect: it is documented from prediabetes through overt diabetes and correlates with hyperglycemia [16,17], and renal insulin clearance proceeds largely by glomerular filtration [18], so renal insulin clearance would be expected to rise. Hyperfiltration would close a self-reinforcing loop, since a higher CLI means less insulin and more glucose, which would drive CLI higher still.

The size of the net association between CLI and glucose is visible in the adjusted trajectories (Figure 3). In particular, besides the previously reported lower glycemic deterioration in T2D individuals with relatively stable CLI over time [3], we show here that a similar relation appears in ND individuals, where adjusted CLI rose with the greatest glycemic deterioration and fell with the least.

Three further points concern the CLI-glucose association. The positive association is a partial effect, seen at equal insulin resistance: in an individual whose glucose control deteriorates as insulin resistance rises, CLI falls. In T2D and in both designs, the association persisted with HbA1c for CLIo, though weaker. This is likely due to HbA1c reflecting weeks of glycemia rather than the test occasion, and being partly therapy-driven in treated individuals. The cohort effect on the temporal changes of CLIb pointed in the same direction as the effect of changing glycemia, but was not accounted for by the glycemic level over follow-up, which was unrelated to the change in CLIb in either cohort. Thus, increased CLIb slopes are an independent feature of the T2D status, and therefore a route to faster glycemic deterioration that the other determinants do not account for.

### 4.3. Insulin resistance, adiposity, and insulin secretion

Insulin resistance, adiposity, and insulin secretion are closely interrelated, and their separate contributions to CLI need to be disentangled. Insulin resistance was the hub of this interrelation, absorbing part of the associations of BMI and of insulin secretion far more than they absorbed its own (Supplementary Results). The association between CLI and insulin resistance may be mediated by the elevated non-esterified fatty acids that accompany it, which reduce hepatic CEACAM1 expression and insulin clearance [19], or by the hyperinsulinemia produced by low CLI, which induces insulin resistance [1,4]. The association was stronger between individuals than within. Stable traits accompanying insulin resistance and lower CLI, genetic or acquired, would contribute to the between-person association but not to changes. Measurement may also play a part: a person-level bias in measured insulin enters both the IR index and CLI, and the visit-to-visit error of a model-derived index weighs more on a change than on a level.

For a given BMI increment, BMI’s association with CLI was more pronounced longitudinally than cross-sectionally, the opposite of insulin resistance. Removing insulin resistance multiplied BMI’s coefficient much more cross-sectionally than longitudinally. Between individuals, therefore, adiposity’s association with CLI is largely subsumed by insulin resistance, whereas within an individual a change in adiposity carries information about CLI that the concurrent change in insulin resistance does not. Similarly, BMI was not an independent cross-sectional determinant of CLI in our earlier analysis, where the non-linear dependence of CLI on ISR was explicitly modeled [2]. Within a person, BMI change tracks diet and physical activity, whose effects on clearance may not act through insulin sensitivity; the longitudinal BMI association therefore points to a route from lifestyle-driven adiposity to CLI, plausibly fatty acid flux, though this remains to be tested. We also found that a higher average BMI independently, though weakly, predicted higher CLIo slopes, as T2D status predicted higher CLIb slopes. Sustained adiposity and a gain in adiposity therefore moved CLIo in opposite directions.

Hypersecretion (higher ISRb, and ISRi for CLIo) contributed independently to CLI reduction in both designs, reproducing our earlier cross-sectional finding that CLI declines with ISR along an explicitly non-linear relation [2], which the linear term used here approximates. This is consistent with the saturation of hepatic insulin extraction at high secretion rates and with the downregulation of hepatic insulin receptors reported with chronically elevated portal insulin, mediated by reduced CEACAM1-promoted receptor recycling [1,4].

### 4.4. β-cell function, age, and sex

The independent, longitudinal association between β-cell function and CLI extends our earlier cross-sectional report [2], based on dose-response secretory parameters obtained without an oral stimulus and unable to assess CLIo. We additionally found an independent role for β-cell potentiation factor ratio on both indices, for which we can offer no specific mechanism. Lower GS, a flatter secretory response to glucose, may imply less pulsatile insulin delivery; since the liver extracts pulses preferentially, fractional extraction would then fall [20]. The compensatory movement of CLI thus extends from the hyperglycemia of insulin resistance to that of β-cell dysfunction, and now within individuals.

Age and sex were independent cross-sectional correlates of CLI. Age’s positive association with CLIo is in agreement with previous observations on hepatic extraction [21,22]. CLIb was lower in females, consistent with [2], whereas CLIo was higher. The sex difference in insulin removal is not uniform across its sites: in a clamp study with hepatic vein sampling, splanchnic extraction was greater in males, whereas peripheral clearance was greater in females [23]. Because hepatic extraction tends to saturate as secretion rises, a larger share of insulin removal is peripheral after the oral load than at fasting. The two indices therefore reflect the two sites in different proportions, which is compatible with the opposite sex differences observed here.

### 4.5. Comparison between designs and CLI indices

Because repeated visits gave nearly the same CLI, the cross-sectional analysis compares individuals and is not distorted by each contributing several visits. In the longitudinal analysis participants are their own controls, so stable differences between people cannot explain its associations. A stable characteristic still counts if it sets how fast CLI changes: T2D status did for CLIb, and average BMI, weakly, for CLIo. Sex and age did not: they entered the models only cross-sectionally.

Testing the same determinants cross-sectionally showed that their direction does not depend on removing fixed differences between individuals, supporting comparability with the prior cross-sectional literature, including [2]. The consistently lower R² of the longitudinal models (Supplementary Results) is an expected consequence of this design, not evidence of weaker determinants. Cross-sectionally, the measured determinants also stand in for correlated unmeasured traits, whereas within-person changes carry a lower ratio of true to error variance, which attenuates coefficients and inflates residual variance [24,25].

Models explained more variability in CLIo than in CLIb. CLIo integrates the full oral-test response, which averages out measurement noise. CLIb, by contrast, is a single fasting ratio, more sensitive to noise when fasting insulin is low, as its lower intraclass correlation suggests. Consistently, the difference disappeared in T2D (Figures S3-S6), where fasting insulin is higher.

### 4.6. Limitations

This study has limitations. Backward stepwise selection can inflate type I error; our selection criteria and stability analyses address this. Insulin is CLI’s denominator and is inversely related to OGIS and the Stumvoll index. Measurement variation in insulin therefore lowers CLI and raises the IR index at once, inflating their negative association. ISR is CLI’s numerator, so variation in it moves outcome and determinant together, attenuating their negative association. The two biases act in opposite directions, both favoring insulin resistance over secretion. Glucose enters both the insulin sensitivity indices and the glycemic determinants, so these terms share information. Taking IR as the principal component of two indices reduces formula-specific error, but not the shared dependence on insulin and glucose. Insulin resistance’s coefficient therefore depends on which glycemic variable the model contains: in the T2D analyses it fell by 44% to 69% when HbA1c replaced fasting and incremental glucose. The linear terms may also misrepresent non-linear dependencies, leaving residual variation for other determinants to absorb, glycemia among them. This appears unlikely for ISR: a cross-sectional analysis that modeled the non-linear ISR-CLI relationship still found an independent glycemia effect [2]. The North European-only cohorts limit generalizability, since CLI differs across ethnic groups [26,27]. Follow-up spanned only four years in ND and three in T2D, over three visits. Medications were not included in the models, as they were not available for all participants.

The cohorts underwent different tests, so cohort differences in test-derived variables cannot be separated from the effect of the test. The cohort term and its interactions absorb this difference, so cohort and test are mixed in those coefficients and in no others. Cross-sectional coefficients also blend between- and within-person variation in proportions that differed between cohorts (Table S2), so a cohort difference may reflect that mixture. Neither reservation applies to BMI and ISRb. They do not depend on the tolerance test, and their between- and within-person mixture was nearly identical in the two cohorts. The first does not apply to CLIb either.

### 4.7. Conclusions

In conclusion, in this large, prospective, deeply phenotyped study, insulin resistance, insulin hypersecretion, β-cell dysfunction and increasing adiposity were each independently associated with declining CLI over time. We show for the first time that these associations hold within individuals, not only across them. Insulin resistance dominated, especially for CLIo, and partly subsumed the contributions of adiposity and secretion. Adiposity nonetheless contributed more within individuals than between them. Worsening glycemic control was associated with higher CLI independently of all of them, within and between individuals and in both cohorts. The two cohorts differed in the same direction: CLIb declined less in T2D, independently of the mechanisms above. Because falling CLI raises circulating insulin and thereby lowers glucose, its fall with insulin resistance and β-cell dysfunction opposes the glycemic deterioration they cause. CLI moves the other way, however, when ISR declines, as in the progression of T2D. Compensation also fails with worsening glycemia and in established T2D, whether through mechanisms we did not measure or through glycemia itself. Identifying the mechanisms responsible, and whether glycemia is one, is the step needed before CLI can be considered a target in preventing glycemic deterioration. This analysis already clarifies that higher age (for CLIo), reduced insulin secretion, T2D status, and, possibly, hyperfiltration contribute to glycemic deterioration via increased CLI.

## Declaration of generative AI and AI-assisted technologies in the manuscript preparation process

During the course of preparing this work, the authors used Claude Opus 5 for the purpose of reviewing and editing the manuscript. Following the use of this tool/service, the authors formally reviewed the content for its accuracy and edited it as necessary. The authors take full responsibility for all the content of this publication.

## Data availability

The individual-level data of the IMI DIRECT study are not publicly available, because the consent given by the participants and data protection regulations do not allow it. The data are held in a secure central repository, where approved researchers can analyze them; they cannot be moved out of it. Requests for access can be sent to the IMI DIRECT data access team.

## Acknowledgements

The authors thank the participants across all IMI DIRECT study centers for their contributions to the study, the staff involved in the design, implementation, and conduction of the study, and the administrative staff of the CNR Institute of Neuroscience, in particular Paola Bianchini, Donatella Chiarini, Maria Gioia D’Anna, Anna Maria Iozzo, Maria Grazia Piga, Francesca Tonin, Barbara Verga and Silvia Zoletto.

## Abbreviations

AUC: area under the curve
BMI: body mass index
CEACAM1: carcinoembryonic antigen-related cell adhesion molecule 1
CI: confidence interval
CLI: insulin clearance
CLIb: fasting insulin clearance
CLIo: oral insulin clearance
Gb: fasting glucose
Gi: incremental glucose
GS: β-cell glucose sensitivity
HbA1c: glycated hemoglobin
IR: insulin resistance
ISR: insulin secretion rate
ISRb: fasting insulin secretion rate
ISRi: incremental insulin secretion rate
ISRstdb: standardized insulin secretion rate in fasting conditions
MMTT: mixed-meal tolerance test
ND: non-diabetic
OGTT: oral glucose tolerance test
PFR: β-cell potentiation factor ratio
RS: β-cell rate sensitivity
T2D: type 2 diabetes

