## Supplementary Material for "Metabolic determinants of insulin clearance within and between individuals: An IMI DIRECT study"

### The IMI DIRECT Consortium


*Members*

Jonathan Adam[a], Jerzy Adamski[b], Kristine H. Allin[c], Anna A. Artati[d], Naeimeh Atabaki Pasdar[e], Karina Banasik[f,g], Anna Barnett[h], Jimmy D. Bell[i], Joline W. Beulens[j], Susanna Bianzano[k], Roberto Bizzotto[l], Amelie Bonnefond[m], Søren Brage[n], Caroline A. Brorsson[f,g], Andrew A. Brown[o], Søren Brunak[p,q], Piotr Jaroslaw Chmura[r], Marc Clos-Garcia[c], Matilda Dale[s], David Davtian[o], Adem Y. Dawed[o], Emmanouil Dermitzakis[t], Christiane Dings[u], Louise Donnelly[o], Line Engelbrechtsen[v], Rebeca Eriksen[w], Massimo Faggiani[l], Yong Fan[x], Juan Fernandez[y], Ian M. Forgie[o], Paul W. Franks[e], Philippe Froguel[m,z], Gary Frost[w], Johann Gassenhuber[aa], Giuseppe N. Giordano[e], Toni Giorgino[ab], Lenka Groeneveld[j], Valborg Gudmundsdóttir[ac], Ramneek Gupta[ad], Mark Haid[ae], Torben Hansen[c], Tue H. Hansen[c], Andrew T. Hattersley[af], Ragna Haussler[ag], Anita M. Hennige[ah], Anita V. Hill[ai], Reinhard W. Holl[aj], Mun-Gwan Hong[ag], Michelle Hudson[ai], Bernd Jablonka[ak], Ulrik Plesner Jacobsen[p], Christopher Jennison[al], Angus G. Jones[af], Tugce Karaderi[f,g], Jane Kaye[am,an], Gwen Kennedy[ao], Maria Klintenberg[ap], Robert W. Koivula[e,aq], Tarja Kokkola[ar], Teemu Kuulasmaa[as], Markku Laakso[ar], Thorsten Lehr[u], Agnete T. Lundgaard[p,q], Liwei Lyu[c], Anubha Mahajan[y], Andrea Mari[l], Gianluca Mazzoni[f,g], Mark I. McCarthy[aq,y], Timothy J. McDonald[af,at], Nicky McRobert[aq], Pascal Mutie[e], Rachel Nice[at], Sabine van Oort[au], Colin N. Palmer[o], Francois Pattou[av], Imre Pavo[aw], Ewan R. Pearson[o], Oluf Pedersen[c], Helle K. Pedersen[f,g], Mandy H. Perry[at], Cornelia P. Prehn[ae], Anna Ramisch[t], Simon Rasmussen[f,g], Violeta Raverdi[av], Martin Ridderstråle[ax], Carlo Alberto Rossi[l,ay], Hartmut Ruetten[az], Femke Rutters[j], Jochen M. Schwenk[ba], Sapna Sharma[bb], Troels Siggaard[r], Iryna Sihinevich[u], Roderick Slieker[bc,bd], Leen M. 't Hart[bd,j], Cecilia E. Thomas[f,g,ag], Melissa K. Thomas[be], Elizabeth L. Thomas[i], Barbara Thorand[bf], Andrea Tura[l], Jagadish Vangipurapu[ar], Henrik Vestergaard[bg], Ana Viñuela[o], Josef K. Vogt[bh], Mark Walker[bi], Agata Wesolowska-Andersen[aq]

*Affiliations*

[a]Research Unit of Molecular Epidemiology, Institute of Epidemiology, Helmholtz Zentrum München, Neuherberg, Germany, [b]Institute of Experimental Genetics, Helmholtz Zentrum München, Neuherberg, Germany, [c]Novo Nordisk Foundation Center for Basic Metabolic Research, Faculty of Health and Medical Sciences, University of Copenhagen, Copenhagen, Denmark, [d]Metabolomics and Proteomics Core (MPC) Helmholtz Zentrum München, German Research Center for Environmental Health, Ingolstädter Landstraße 1, 85764 Neuherberg, Germany, [e]Genetic and Molecular Epidemiology Unit, Lund University Diabetes Centre, Department of Clinical Sciences, CRC, Lund University, SUS, Malmö, Sweden, [f]Section for Bioinformatics, Department of Health Technology, Technical University of Denmark, Kgs. Lyngby, Denmark, [g]Disease Systems Biology Program, Novo Nordisk Foundation Center for Protein Research, Faculty of Health and Medical Sciences, University of Copenhagen, Copenhagen, Denmark, [h]NHS Research Scotland Diabetes, School of Medicine, University of Dundee, Dundee, United Kingdom, DD1 9SY, [i]Research Centre for Optimal Health, Department of Life Sciences, University of Westminster, London, United Kingdom, [j]Department of Epidemiology and Data Science, Amsterdam UMC, Amsterdam, The Netherlands, [k]Boehringer Ingelheim International GmbH, Therapeutic Area CardioMetabolism and Respiratory Medicine, Ingelheim am Rhein, Germany, [l]Institute of Neuroscience (IN), National Research Council of Italy (CNR), Padua, Italy, [m]INSERM UMR 1283, CNRS UMR 8199, European Genomic Institute for

Diabetes (EGID), Institut Pasteur de Lille, University of Lille, Lille University Hospital, Lille, F-59000, France, [n]IMS Epidemiology, University of Cambridge, Cambridge, United Kingdom, [o]Population Health & Genomics, School of Medicine, University of Dundee, Dundee, United Kingdom, [p]Novo Nordisk Foundation Center for Protein Research, University of Copenhagen, Copenhagen, Denmark, [q]Section for Bioinformatics, Department of Health Technology, Technical University of Denmark, Kongens Lyngby, Denmark, [r]Department of Public Health, University of Copenhagen, Copenhagen, Denmark, [s]Internal Medicine, Institute of Clinical Medicine, University of Eastern Finland, Kuopio, Finland, [t]Department of Genetic Medicine and Development, University of Geneva Medical School, Geneva, Switzerland, [u]Clinical Pharmacy, Saarland University, Saarbrücken, Germany, [v]Novo Nordisk Center for Basic Metabolic Research, Section of Metabolic Genetics, Faculty of Health and Medical Science, University of Copenhagen, Copenhagen, Denmark, [w]Section for Nutrition Research, Faculty of Medicine, Imperial College London, London, United Kingdom, [x]Novo Nordisk Foundation Center for Basic Metabolic Research, Faculty of Health and Medical Science, University of Copenhagen, Copenhagen, Denmark, [y]Wellcome Centre for Human Genetics, University of Oxford, Oxford, United Kingdom, [z]Department of Metabolism, Digestion and Reproduction, Imperial College London, London, United Kingdom, [aa]TMED, Sanofi-Aventis Deutschland GmbH, Frankfurt, Germany, [ab]Biophysics Institute (IBF-CNR), National Research Council of Italy, Milan, Italy, and Department of Biosciences, University of Milan, Milan, Italy, [ac]Section for Bioinformatics, Department of Health Technology, Technical University of Denmark, Kgs. Lyngby, Denmark; Disease Systems Biology Program, Novo Nordisk Foundation Center for Protein Research, Faculty of Health and Medical Sciences, University of Copenhagen, Copenhagen, Denmark, [ad]Novo Nordisk Research Centre Oxford, Oxford, United Kingdom, [ae]Research Unit Molecular Endocrinology and Metabolism, Genome Analysis Center, Helmholtz Zentrum München, German Research Center for Environmental Health, Ingolstädter Landstraße 1, 85764 Neuherberg, Germany, [af]Institute of Clinical and Biological Sciences, University of Exeter Medical School, Exeter, United Kingdom, [ag]Affinity Proteomics, Science for Life Laboratory, School of Engineering Sciences in Chemistry, Biotechnology and Health, KTH - Royal Institute of Technology, Solna, Sweden, [ah]Boehringer Ingelheim International GmbH, Medicine Cardiometabolism and Respiratory, Biberach an der Riss, Germany, [ai]NIHR Exeter Clinical Research Facility, University of Exeter Medical School, Exeter, United Kingdom, [aj]Institute for Epidemiology and Medical Biometry, ZIBMT, University of Ulm, Ulm, Germany, [ak]Strategy & Innovation, Sanofi-Aventis Deutschland GmbH, Frankfurt, Germany, [al]Department of Mathematical Sciences, University of Bath, Bath, United Kingdom, [am]Centre for Health, Law and Emerging Technologies (HeLEX), Faculty of Law, University of Oxford, Oxford, United Kingdom, [an]Centre for Health, Law and Emerging Technologies (HeLEX), Melbourne Law School, University of Melbourne, Carlton, Victoria, Australia, [ao]Immunoassay Biomarker Core Laboratory, School of Medicine, Ninewells Hospital, Dundee, United Kingdom, [ap]VO Endokrinologi, Enheten för diabetesstudier Lasarettsgatan 15, Skånes Universitetssjukhus i Lund, Lund, Sweden, [aq]Oxford Centre for Diabetes, Endocrinology and Metabolism, Radcliffe Department of Medicine, University of Oxford, Oxford, United Kingdom, [ar]Institute of Clinical Medicine, Internal Medicine, University of Eastern Finland, Kuopio, Finland, [as]Institute of Biomedicine, Bioinformatics Center, University of Eastern Finland, 70210 Kuopio, Finland, [at]Blood Sciences, Royal Devon and Exeter NHS Foundation Trust, Exeter, United Kingdom, [au]Department of Epidemiology & Biostatistics, Amsterdam UMC, Amsterdam, The Netherlands, [av]Inserm, Univ Lille, CHU Lille, Lille Pasteur Institute, EGID,

Lille, France, [aw]Eli Lilly Regional Operations GmbH, Vienna, Austria, [ax]Clinical Obesity, Lund University Diabetes Centre, Department of Clinical Sciences, Clinical Research Centre, Lund University, Skåne University Hospital Malmö, Malmö, Sweden, [ay]Department of Cellular, Computational and Integrative Biology (CIBIO), University of Trento, Trento, Italy, [az]Boehringer Ingelheim Pharma GmbH & Co. KG, Ingelheim, Germany, [ba]Science for Life Laboratory, Department of Protein Science, KTH Royal Institute of Technology, Solna, Sweden, [bb]Research Unit of Molecular Epidemiology, Institute of Epidemiology, German Research Center for Environmental Health, Helmholtz Zentrum München, Neuherberg, Germany, [bc]Department of Epidemiology and Biostatistics, Amsterdam UMC, Amsterdam, The Netherlands, [bd]Department of Cell and Chemical Biology, Leiden University Medical Center, Leiden, The Netherlands, [be]Eli Lilly and Company, Indianapolis, Indiana, USA, [bf]Institute of Epidemiology, Research Unit of Diabetes Epidemiology, Helmholtz Zentrum München, German Research Center for Environmental Health, Neuherberg, Germany, and German Center for Diabetes Research (DZD), München-Neuherberg, Germany, [bg]Bornholms Hospital, Rønne, Denmark; Novo Nordisk Foundation Center for Basic Metabolic Research, Faculty of Health and Medical Sciences, University of Copenhagen, Copenhagen, Denmark, [bh]Novo Nordisk Center for Basic Metabolic Research, Faculty of Health and Medical Science, University of Copenhagen, Copenhagen, Denmark, [bi]Translational and Clinical Research Institute, Faculty of Medical Sciences, Newcastle University, Newcastle, United Kingdom

### Supplementary Methods

#### *Participant selection and missing data*

Participants were excluded if they were positive for both glutamic acid decarboxylase (GAD, ≥ 11 U/mL) and insulinoma-associated antigen-2 (IA-2, > 7.5 U/mL) autoantibodies, if they received insulin therapy at any follow-up visit, or if data on the variables considered were missing at both follow-up visits. No values were imputed: all models were fitted on participants with complete data on the outcomes and on all candidate determinants.

#### *Data pre-processing*

Continuous parameters, both outcomes and candidate determinants, but not the parameters with additive or incremental nature (age, BMI, and Gi), were transformed using the Yeo-Johnson power transformation prior to analysis to approximate a normal distribution. This transformation is an extension of the Box-Cox one that can also handle zeroes and negative values. The algorithm requires a lambda value that was estimated separately for each parameter. The Yeo-Johnson transformation and the computation of IR (via principal components analysis) were performed on the ND and T2D cohorts together.

Sex was recorded for each participant as female or male.

#### *Model fitting and software*

All models during the iterative process of variable selection were fitted via maximum likelihood (ML) to ensure correct AIC-based comparison, while the final models were estimated via REML (Restricted Maximum Likelihood), which gives less biased estimates of the variance components.

All analyses were performed with R version 4.3.1, using the “lme4” and “lmerTest” libraries; p values and denominator degrees of freedom for fixed effects were obtained by Satterthwaite’s approximation, as implemented in lmerTest.

#### *Removal of determinants one at a time*

To interpret the stepwise-detected associations, we re-evaluated each determinant's coefficient and significance after removing, one at a time, the other determinants. An increase in the coefficient's magnitude upon exclusion indicated absorption of the association by that variable, consistent with mediation or confounding; a decrease indicated that the association emerges only with that variable held constant ("suppression").

Results of this analysis are reported below only when revealing sensitive elements of the models: p crossing 0.05, or a coefficient changing sign.

#### *Cross-validated $R^2$ and stability analysis*

The stability of each model selected by stepwise procedure was assessed by repeated stratified k-fold cross-validation (10 folds, 5 repeats). Folds were formed at the individual level, so that no individual contributed to both the training and the held-out partition: participants were grouped into deciles of their first observation of the outcome, the baseline value in the cross-sectional analyses and the first inter-visit change in the longitudinal ones, and allocated across folds from within each decile; all remaining observations were then assigned to the fold of the corresponding individual. For each training fold the full backward-elimination procedure was re-run.

Selection frequency was defined as the proportion of the 50 fits (10 folds × 5 repeats) in which each candidate determinant was retained in the final model. For each fold, the model fitted on the training partition was evaluated on the held-out partition, and the cross-validated incremental $R^2$ was averaged across folds and repetitions.

Selection frequencies are reported when below 0.6.

##### *Logistic analysis*

To test whether the direction and statistical significance of each association are preserved when only the extremes of the CLI distribution are considered, we refitted the primary longitudinal model, its cross-sectional refit, and the cross-sectional stepwise model as logistic models, keeping each model’s determinant set.

The continuous outcome was redefined as a binary variable representing its first and third tertiles, discarding the middle tertile. In the longitudinal dataset, these tertiles correspond to the largest decreases and increases of CLI over time, while in the cross-sectional dataset they correspond to the lowest and highest values of CLI.

The models were refitted as logistic mixed-effects regressions (binomial family) with the glmer function (lme4 library), using the same random-effects structure of the linear version.

Results of this analysis are reported only when the direction or the significance of an association differed from the linear version.

##### *Collinearity between changes and inter-visit means*

For each determinant, we assessed the correlation between its interval-specific change and mean. A non-negligible correlation ($|r| > 0.3$) indicates residual collinearity between the two terms, which could inflate the standard errors of both coefficients and make their selection and relative weighting in the backward stepwise procedure less stable; thus, any resulting distinction between a “change” and a “level” effect for that determinant must be interpreted with caution.

### Supplementary Results

#### *Redistribution among insulin resistance, BMI and insulin secretion*

When the IR index was removed, BMI’s coefficient increased by factors of 5.0 and 2.9 in the two cross-sectional models (for CLIo and CLIb, respectively) and of 1.8 and 1.5 in the two longitudinal models, and the coefficients of fasting and incremental insulin secretion by 1.25 to 2.8, all remaining significant; conversely, removing BMI or insulin secretion increased the IR coefficient by no more than 1.7 times, the largest increase being longitudinal.

A similar but smaller displacement appeared when HbA1c replaced Gb and Gi in the T2D models, where IR remained in the model with a reduced coefficient rather than being removed. Since glucose and the insulin sensitivity indices share information, the weaker glycemic determinant reduced IR’s coefficient, by about half longitudinally and to between one third and one half cross-sectionally, while BMI’s increased. The increase was marked cross-sectionally, where BMI overtook IR ($\beta = -0.37$ vs. $-0.15$ for CLIo and $-0.29$ vs. $-0.20$ for CLIb in the *T2D_HBA1C from CS* models); the glycemic term also lost the most explanatory weight cross-sectionally (incremental $R^2$ 0.069 vs. 0.005, against 0.021 vs. 0.007 longitudinally). Longitudinally the increase was smaller and BMI’s two estimates overlapped (Fig. 2).

BMI was correlated with the IR index in T2D ($r = 0.42$ on changes, 0.54 on values) and only weakly with Gb (0.26 and 0.11) and Gi (0.10 and not significant). A direct uptake of the association released by the glucose terms would have made BMI’s coefficient less negative, since these terms were positive; it became more negative in all four models, consistent with BMI taking up part of the association released by IR.

The asymmetry between the two was confined to the cross-sectional models: longitudinally, BMI’s increase on IR removal (1.8 and 1.5) was of the same order as IR’s increase on removing BMI or secretion (up to 1.7), and BMI’s increase under HbA1c did not exceed the uncertainty of its estimates. Between individuals the shared association with CLI thus appears to be carried mainly by insulin resistance, whereas within individuals the two terms are more nearly interchangeable.

#### *Suppression and absorption among determinants*

In the longitudinal analysis, GS's association with CLI was suppressed in the absence of Gi (both indices), IR or ISRi (CLIo); PFR's with CLIo in the absence of Gi or ISRi; and Gb's with CLIo in the absence of IR, strongly enough to invert its sign without loss of significance.

In the cross-sectional analysis, PFR's association with CLIo was again suppressed in the absence of Gi, and Gb's with CLIo in the absence of IR, again inverting its sign without loss of significance. In addition, GS's association with CLIb was suppressed in the absence of IR or Gi; RS's with CLIo in the absence of IR; ISRstdb's with CLIb in the absence of Gb or ISRb, in the latter case inverting its sign without loss of significance; and Gb's with CLIb in the absence of IR or ISRb.

#### *β-cell determinants in the cross-sectional analysis*

The cross-sectional analysis was run in two forms: the longitudinal determinant set re-estimated on CLI values, and a separate cross-sectional selection. They differ in which β-cell parameters they retain. GS was retained for CLIo by the re-estimated longitudinal model but not by the cross-sectional selection, which retained RS. For CLIb the cross-sectional selection kept GS and PFR, and added ISRstdb.

CLIo was lower at higher rate sensitivity, whereas GS, PFR, and ISRstdb all accompanied higher CLI.

##### *Re-estimation within each cohort*

The longitudinal and cross-sectional models were re-estimated in each cohort separately (Fig. 2). The two cohorts underwent different tolerance tests, an OGTT in ND and a mixed meal in T2D.

The association of both indices with Gi was retained in each cohort and in both designs, and their association with Gb in each cohort cross-sectionally.

The independent associations of CLIo with GS and PFR, and of CLIb with GS, lost significance in the T2D cohort alone (except PFR in the logistic CLIo model). The longitudinal association of CLIo with Gb and the cross-sectional associations with age and sex also lost significance in T2D. The association of the inter-visit mean of BMI with the CLIo change, in contrast, was lost in the ND cohort alone.

##### *Explanatory power of the longitudinal and cross-sectional designs*

Among the time-varying determinants independent of the tolerance test, only BMI and ISRb varied between and within individuals in similar proportions in the two cohorts (Table S2), allowing a descriptive comparison: ISRb's association was stronger in T2D for CLIb and weaker for CLIo, in both designs, while BMI's cross-sectional association was much weaker in ND, being non-significant for CLIo.

Applied to the cross-sectional data without cross-validation, the longitudinal determinant set explained 0.58 for CLIo and 0.41 for CLIb, against 0.40 and 0.19 in the longitudinal data. The gap between designs therefore does not arise from the different determinant sets.

##### *Frequencies of selection from cross-validation*

GS had a low cross-validation selection frequency in the longitudinal CLIo model (0.3).

##### *Collinearity between changes and inter-visit means*

Correlations between changes and inter-visit means were between -0.3 and 0.3 for all tested determinants in the longitudinal analyses.

##### *Sensitivity of cohort comparisons to the Yeo-Johnson transformation*

A single $\lambda$ was estimated for each variable on the pooled dataset, so the transformation does not differ between the cohorts; because it is non-linear, we verified that the cohort comparisons reported here are not artefacts of the scale. Confirmation or non-confirmation of an association within a cohort, which is the form of most of those comparisons, is invariant to the scale, since the t and p values of a coefficient do not change when its variable is rescaled within a model.

Comparisons of magnitude, in particular those of the ISRb and BMI coefficients, are expressed as standardized coefficients, and each model was standardized by the standard deviations of its own estimation sample, so a scale factor shared by a coefficient and by its standardization cancels. The legend of Table S2 admits such comparisons only for determinants that do not depend on the type of test and whose intraclass correlation is similar in the two cohorts, which leaves ISRb and BMI. Their scale factors depart from unity by no more than about 6%, so the three conditions converge on the same pair. The cancellation requires the transformation to be locally close to linear in the logarithm, which held in these data.

The ratio of the standard deviation of a transformed variable to that of its $\log_2$ was stable within each cohort across intervals, across analysis subsets, and between values and interval changes (0.214 in both cohorts for CLIb; 0.247 and 0.232 in ND and T2D for CLIo). The departure from linearity, assessed by comparing the slope of the transformation estimated from the mean interval changes with the slope estimated from their standard deviations, which coincide only where the transformation is linear in the logarithm, was below 2% for CLIb and 5% for CLIo. Cohort differences in the change of CLI, expressed as percentages, computed on the transformed scale and directly on $\log_2$ values accordingly agreed to within 0.3 percentage points.

Cohort-by-determinant interactions were estimated in the pooled model, where that cancellation does not apply, and were therefore checked separately. An interaction would be entirely an artefact of the scale if the ratio of the two cohort-specific coefficients equalled the ratio of the cohort scale factors: that coefficient ratio was 2.08 for IR against a scale value of 1.07, and 0.17 for ISRi against a range of 0.71 to 1.27, the scale factor of ISRi being unknown in sign as well as in magnitude.

*Table S1. Bivariate correlations of oral and fasting insulin clearance with their candidate determinants, by cohort.*

**Changes between consecutive visits (changes, apart from “Female”):**

| Determinant | ND, CLIo | ND, CLIb | T2D, CLIo | T2D, CLIb |
|---|---|---|---|---|
| IR | -0.47 (***) | -0.26 (***) | -0.33 (***) | -0.31 (***) |
| BMI | -0.34 (***) | -0.26 (***) | -0.29 (***) | -0.29 (***) |
| Gb | -0.18 (***) | -0.18 (***) | -0.16 (***) | -0.27 (***) |
| Gi | -0.14 (***) | -0.05 (**) | ns | ns |
| ISRb | -0.37 (***) | -0.32 (***) | -0.26 (***) | -0.39 (***) |
| ISRi | -0.29 (***) | ns | -0.25 (***) | 0.07 (*) |
| ISRstdb | -0.08 (***) | ns | ns | 0.10 (**) |
| GS | -0.05 (**) | ns | -0.09 (**) | ns |
| RS | -0.04 (*) | ns | ns | ns |
| PFR | 0.08 (***) | 0.13 (***) | ns | 0.13 (***) |
| Female | ns | ns | ns | ns |

**Inter-visit means vs CLI changes:**

| Determinant | ND, CLIo | ND, CLIb | T2D, CLIo | T2D, CLIb |
|---|---|---|---|---|
| IR | ns | ns | 0.12 (***) | ns |
| BMI | ns | ns | 0.10 (***) | 0.06 (*) |
| Gb | ns | ns | 0.12 (***) | ns |
| Gi | 0.03 (**) | ns | 0.06 (*) | ns |
| ISRb | ns | ns | 0.10 (***) | 0.06 (*) |
| ISRi | ns | ns | ns | ns |
| ISRstdb | ns | ns | ns | ns |
| GS | ns | ns | -0.08 (**) | ns |
| RS | ns | ns | ns | ns |
| PFR | ns | ns | ns | ns |
| Age | ns | 0.02 (*) | -0.09 (**) | ns |

**Values:**

| Determinant | ND, CLIo | ND, CLIb | T2D, CLIo | T2D, CLIb |
|---|---|---|---|---|
| IR | -0.68 (***) | ns | -0.57 (***) | -0.58 (***) |
| BMI | -0.44(***) | -0.37 (***) | -0.52 (***) | -0.52 (***) |
| Gb | -0.22 (***) | -0.19 (***) | ns | -0.19 (***) |
| Gi | -0.21 (***) | -0.11 (***) | ns | -0.08 (*) |
| ISRb | -0.58 (***) | -0.46 (***) | -0.52 (***) | -0.54 (***) |
| ISRi | -0.55 (***) | -0.21 (***) | -0.35 (***) | -0.09 (**) |
| ISRstdb | -0.27 (***) | -0.18 (***) | -0.22 (***) | -0.10 (**) |
| GS | -0.29 (***) | -0.14 (***) | -0.23 (***) | ns |
| RS | -0.20 (***) | -0.17 (***) | -0.23 (***) | -0.15 (***) |
| PFR | 0.18 (***) | 0.22 (***) | 0.13 (***) | 0.22 (***) |
| Female | 0.06 (**) | -0.12 (***) | ns | ns |
| Age | ns | ns | 0.11 (**) | 0.14 (***) |

Values are Pearson correlation coefficients (point-biserial for sex), computed on residuals as described below. Changes, inter-visit means, and values were first residualized on the interval (changes and inter-visit means) or the visit (values), so that the correlations are adjusted for occasion but not for the other determinants. $P$ values are two-sided and were obtained by permutation: subjects were permuted as whole blocks within strata defined by the number of observations each subject contributed, so that the correlation among repeated measures of the same subject is preserved under the null hypothesis. With 5,000 permutations the smallest attainable p value is 0.0002. For time-invariant characteristics (sex), the value itself rather than a change was correlated with the CLI change.

BMI: body mass index; CLIo: oral insulin clearance; CLIb: fasting insulin clearance; Gb: fasting glucose; Gi: incremental glucose; GS: β-cell glucose sensitivity; IR: insulin resistance; ND: non-diabetic; ISRb: fasting insulin secretion rate; ISRi: incremental insulin secretion rate; ISRstdb: standardized insulin secretion rate at fasting; PFR: β-cell potentiation factor ratio; RS: β-cell rate sensitivity.

ns: not significant at $p = 0.05$; *: $p < 0.05$; **: $p < 0.01$; ***: $p < 0.001$.

*Table S2. Variability of insulin clearance and of its determinants between and within individuals, by cohort.*

| Parameter | Stimulus-dependent | ICC, ND | ICC, T2D | Difference |
|---|---|---|---|---|
| CLIo | Yes | 0.74 | 0.75 | −0.01 |
| CLIb | No | 0.62 | 0.70 | −0.07 |
| BMI | No | 0.94 | 0.92 | 0.02 |
| ISRb | No | 0.77 | 0.75 | 0.02 |
| ISRstdb | Yes | 0.54 | 0.61 | −0.07 |
| PFR | Yes | 0.40 | 0.31 | 0.08 |
| Gi | Yes | 0.65 | 0.57 | 0.08 |
| GS | Yes | 0.53 | 0.62 | −0.08 |
| RS | Yes | 0.42 | 0.31 | 0.12 |
| ISRi | Yes | 0.70 | 0.56 | 0.14 |
| Gb | No | 0.59 | 0.42 | 0.17 |
| IR | Yes | 0.76 | 0.59 | 0.17 |

Values are intraclass correlation coefficients (ICC), that is, the proportion of a variable’s variability that lies between individuals rather than within the same individual over time, estimated at the visit level from models with the subject identifier as the only term, on the variables as entered in the regression models, separately in the non-diabetic (ND) and type 2 diabetes (T2D) cohorts. All 95% confidence intervals were within ±0.05 of the estimate. A cross-sectional coefficient mixes the between-individual and the within-individual association in proportions set by the determinant’s ICC, so a cohort difference in such a coefficient may reflect a difference in that mixture rather than a difference in the association itself. Determinants are ordered by the absolute between-cohort difference: only BMI and ISRb differ by 0.02 or less, the next smallest difference being 0.07, so they are the only two whose cohort comparison is not affected by the mixture. Age and sex are not listed because sex does not vary within a person and age varies almost deterministically over three to four years, so neither carries a mixture that could differ between the cohorts. Stimulus-dependent variables are those derived from the post-load part of the tolerance test, which differed between cohorts (OGTT in ND, mixed meal in T2D).

BMI: body mass index; CLIo: oral insulin clearance; CLIb: fasting insulin clearance; Gb: fasting glucose; Gi: incremental glucose; GS: β-cell glucose sensitivity; IR: insulin resistance; ISRb: fasting insulin secretion rate; ISRi: incremental insulin secretion rate; ISRstdb: standardized insulin secretion rate at fasting; PFR: β-cell potentiation factor ratio; RS: β-cell rate sensitivity.

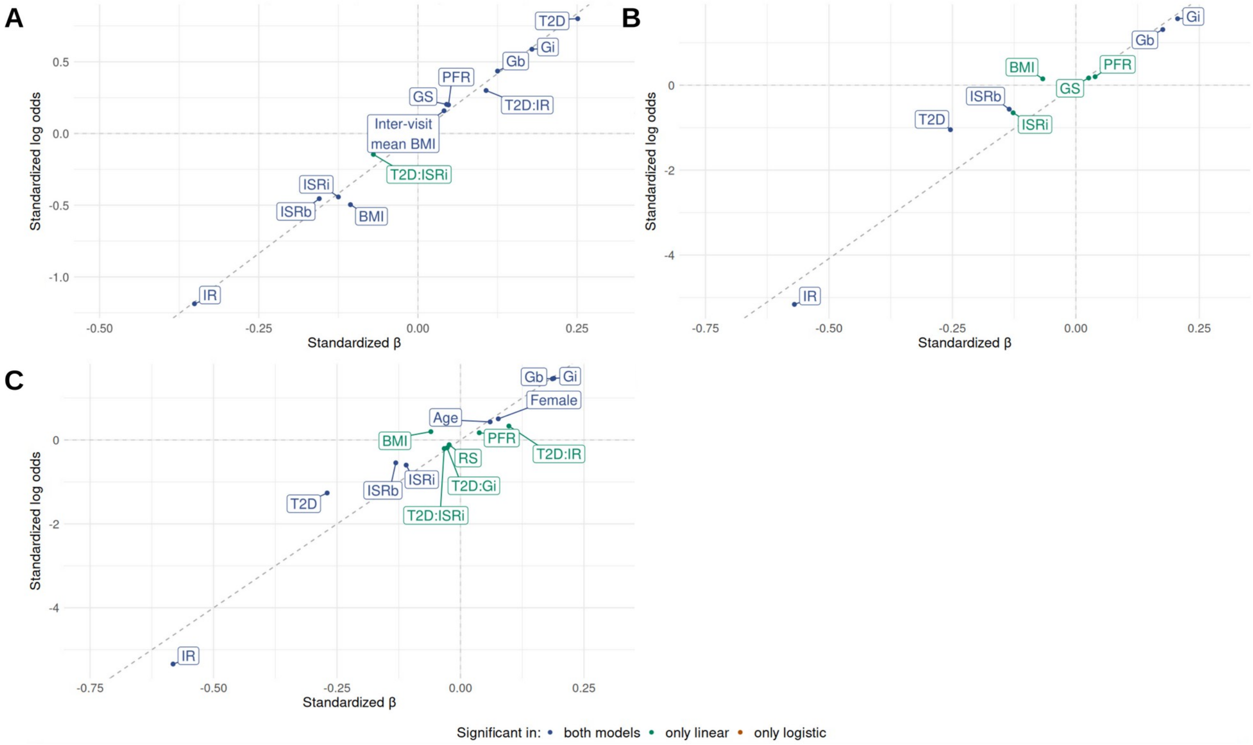


*Figure S1: Comparison between the linear and logistic versions of the oral insulin clearance models.* A: longitudinal model from longitudinal stepwise selection (LONG); B: cross-sectional model using determinants from the LONG model (CS from LONG); C: cross-sectional model from cross-sectional stepwise selection (CS). Each point is a model term. The x-axis shows the standardized β coefficient from the linear model, while the y-axis shows the standardized log odds from the logistic version of the model. The dashed line has a slope equal to the ratio between the overall ranges of the standardized log odds and of the standardized coefficients, and is a reference for comparing relative magnitudes across determinants rather than an identity line. Color indicates the model(s) in which the term was statistically significant ($p < 0.05$).

CLIo: oral insulin clearance; BMI: body mass index; Female: half the difference between females and males; Gb: fasting glucose; Gi: incremental glucose; GS: β-cell glucose sensitivity; IR: insulin resistance; ISRb: fasting insulin secretion rate; ISRi: incremental insulin secretion rate; PFR: β-cell potentiation factor ratio; RS: β-cell rate sensitivity; T2D: half the difference between the T2D and non-diabetic cohorts; T2D:"xxx": half the difference between the effects of parameter "xxx" in the T2D and non-diabetic cohorts, the coefficient of "xxx" itself being the mean of its effects in the two cohorts.

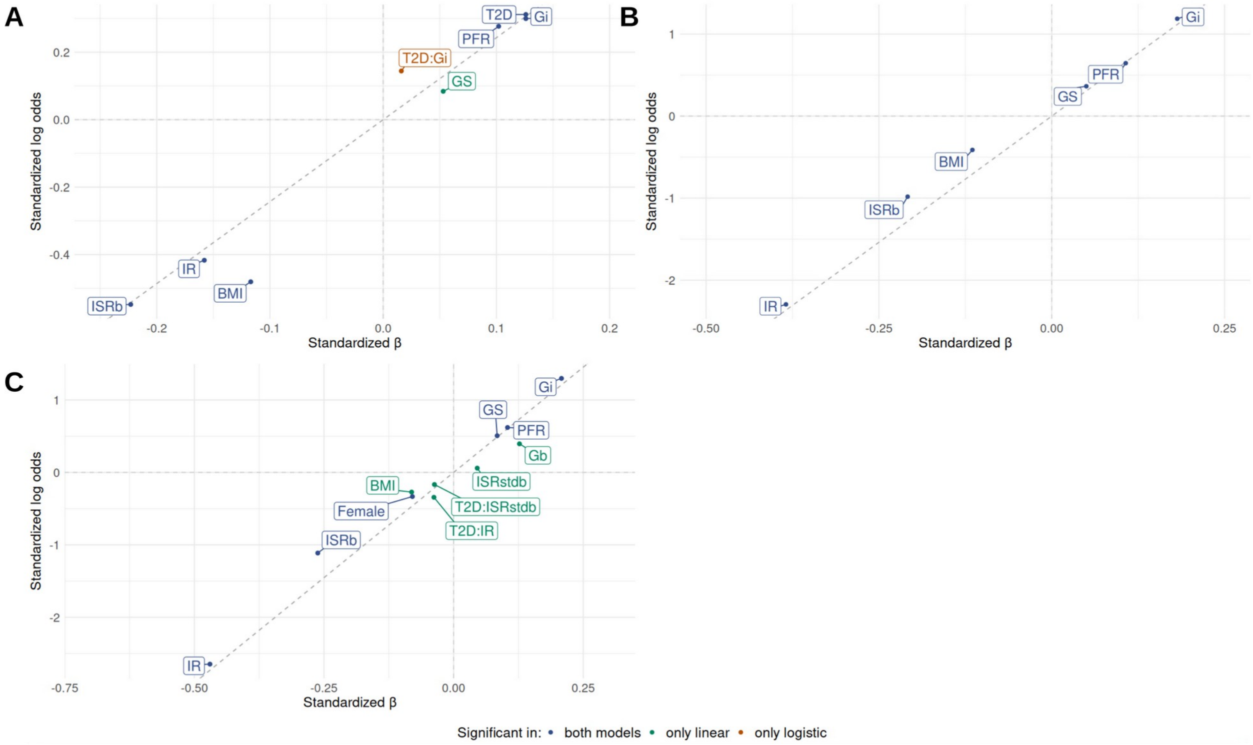



*Figure S2: Comparison between the linear and logistic versions of the fasting insulin clearance models.* A: longitudinal model from longitudinal stepwise selection (LONG); B: cross-sectional model using determinants from the LONG model (CS from LONG); C: cross-sectional model from cross-sectional stepwise selection (CS). Each point is a model term. The x-axis shows the standardized β coefficient from the linear model, while the y-axis shows the standardized log odds from the logistic version of the model. The dashed line has a slope equal to the ratio between the overall ranges of the standardized log odds and of the standardized coefficients, and is a reference for comparing relative magnitudes across determinants rather than an identity line. Color indicates the model(s) in which the term was statistically significant ($p < 0.05$).

BMI: body mass index; Female: half the difference between females and males; Gb: fasting glucose; Gi: incremental glucose; GS: β-cell glucose sensitivity; IR: insulin resistance; ISRb: fasting insulin secretion rate; ISRstdb: standardized insulin secretion rate at fasting; PFR: β-cell potentiation factor ratio; T2D: half the difference between the T2D and non-diabetic cohorts; T2D:"xxx": half the difference between the effects of parameter "xxx" in the T2D and non-diabetic cohorts, the coefficient of "xxx" itself being the mean of its effects in the two cohorts.

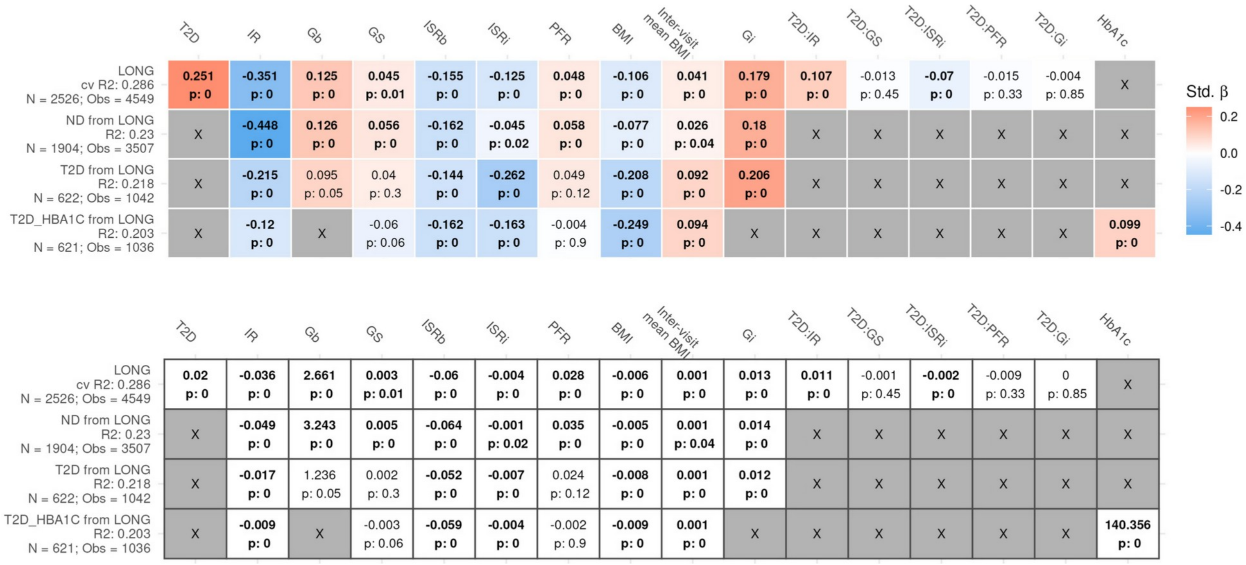

| | T2D | IR | Gb | GS | ISRb | ISRi | PFR | BMI | Inter-visit mean BMI | Gi | T2D:IR | T2D:GS | T2D:ISRi | T2D:PFR | T2D:Gi | HbA1c |
|---|---|---|---|---|---|---|---|---|---|---|---|---|---|---|---|---|
| LONG<br>cv R2: 0.286<br>N = 2526; Obs = 4549 | **0.251<br>p: 0** | **-0.351<br>p: 0** | **0.125<br>p: 0** | **0.045<br>p: 0.01** | **-0.155<br>p: 0** | **-0.125<br>p: 0** | **0.048<br>p: 0** | **-0.106<br>p: 0** | **0.041<br>p: 0** | **0.179<br>p: 0** | **0.107<br>p: 0** | -0.013<br>p: 0.45 | **-0.07<br>p: 0** | -0.015<br>p: 0.33 | -0.004<br>p: 0.85 | X |
| ND from LONG<br>R2: 0.23<br>N = 1904; Obs = 3507 | X | **-0.448<br>p: 0** | **0.126<br>p: 0** | **0.056<br>p: 0** | **-0.162<br>p: 0** | **-0.045<br>p: 0.02** | **0.058<br>p: 0** | **-0.077<br>p: 0** | **0.026<br>p: 0.04** | **0.18<br>p: 0** | X | X | X | X | X | X |
| T2D from LONG<br>R2: 0.218<br>N = 622; Obs = 1042 | X | **-0.215<br>p: 0** | 0.095<br>p: 0.05 | 0.04<br>p: 0.3 | **-0.144<br>p: 0** | **-0.262<br>p: 0** | 0.049<br>p: 0.12 | **-0.208<br>p: 0** | **0.092<br>p: 0** | **0.206<br>p: 0** | X | X | X | X | X | X |
| T2D_HBA1C from LONG<br>R2: 0.203<br>N = 621; Obs = 1036 | X | **-0.12<br>p: 0** | X | -0.06<br>p: 0.06 | **-0.162<br>p: 0** | **-0.163<br>p: 0** | -0.004<br>p: 0.9 | **-0.249<br>p: 0** | **0.094<br>p: 0** | X | X | X | X | X | X | **0.099<br>p: 0** |



| | T2D | IR | Gb | GS | ISRb | ISRi | PFR | BMI | Inter-visit mean BMI | Gi | T2D:IR | T2D:GS | T2D:ISRi | T2D:PFR | T2D:Gi | HbA1c |
|---|---|---|---|---|---|---|---|---|---|---|---|---|---|---|---|---|
| LONG<br>cv R2: 0.286<br>N = 2526; Obs = 4549 | **0.02<br>p: 0** | **-0.036<br>p: 0** | **2.661<br>p: 0** | **0.003<br>p: 0.01** | **-0.06<br>p: 0** | **-0.004<br>p: 0** | **0.028<br>p: 0** | **-0.006<br>p: 0** | **0.001<br>p: 0** | **0.013<br>p: 0** | **0.011<br>p: 0** | -0.001<br>p: 0.45 | **-0.002<br>p: 0** | -0.009<br>p: 0.33 | 0<br>p: 0.85 | X |
| ND from LONG<br>R2: 0.23<br>N = 1904; Obs = 3507 | X | **-0.049<br>p: 0** | **3.243<br>p: 0** | **0.005<br>p: 0** | **-0.064<br>p: 0** | **-0.001<br>p: 0.02** | **0.035<br>p: 0** | **-0.005<br>p: 0** | **0.001<br>p: 0.04** | **0.014<br>p: 0** | X | X | X | X | X | X |
| T2D from LONG<br>R2: 0.218<br>N = 622; Obs = 1042 | X | **-0.017<br>p: 0** | 1.236<br>p: 0.05 | 0.002<br>p: 0.3 | **-0.052<br>p: 0** | **-0.007<br>p: 0** | 0.024<br>p: 0.12 | **-0.008<br>p: 0** | **0.001<br>p: 0** | **0.012<br>p: 0** | X | X | X | X | X | X |
| T2D_HBA1C from LONG<br>R2: 0.203<br>N = 621; Obs = 1036 | X | **-0.009<br>p: 0** | X | -0.003<br>p: 0.06 | **-0.059<br>p: 0** | **-0.004<br>p: 0** | -0.002<br>p: 0.9 | **-0.009<br>p: 0** | **0.001<br>p: 0** | X | X | X | X | X | X | **140.356<br>p: 0** |

*Figure S3: $R^2$ values, sample sizes, β coefficients, and p values of the final models from the longitudinal analyses on oral insulin clearance.* β coefficients are standardized in the upper part of the figure, unstandardized in the lower part. Each row is specific for a different analysis: longitudinal model from longitudinal stepwise selection (*LONG*), *LONG* model estimated only on ND subjects (*ND from LONG*), *LONG* model estimated only on T2D patients (*T2D from LONG*), *LONG* model estimated only on T2D patients and replacing Gb and Gi with $HbA_{1c}$ (*T2D_HBA1C from LONG*). The columns list the variables present in at least one model. Interval effects are not shown. Changes of parameters are denoted by the parameter name alone, whereas inter-visit means are named explicitly. Both insulin clearance and the continuous determinants other than age, BMI, and Gi were Yeo-Johnson transformed before analysis, so the coefficients do not refer to the original units. A crossed cell means that the variable was not a candidate.

cv $R^2$: cross-validated $R^2$; $R^2$: non-cross-validated $R^2$; N: number of individuals; Obs: number of observations; BMI: body mass index; Gb: fasting glucose; Gi: incremental glucose; GS: β-cell glucose sensitivity; IR: insulin resistance; ISRb: fasting insulin secretion rate; ISRi: incremental insulin secretion rate; ND: non-diabetic; PFR: β-cell potentiation factor ratio; T2D: half the difference between the T2D and ND cohorts; T2D:"xxx": half the difference between the effects of parameter "xxx" in the T2D and ND cohorts, the coefficient of "xxx" itself being the mean of its effects in the two cohorts.

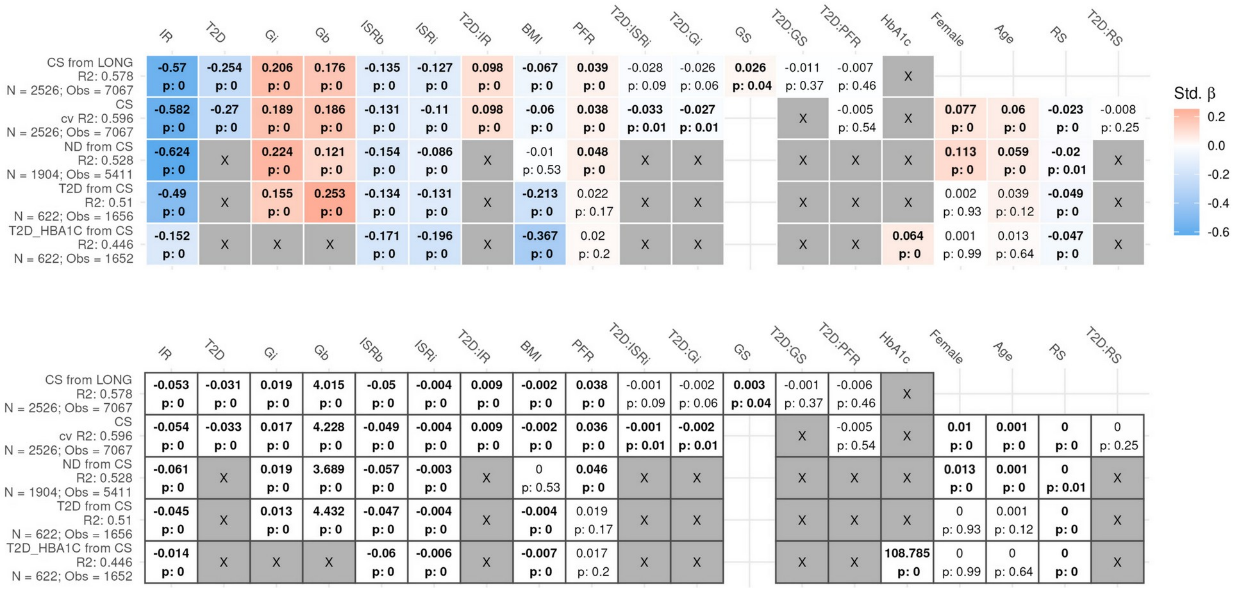



| | IR | T2D | Gi | Gb | ISRb | ISRi | T2D:IR | BMI | PFR | T2D:ISRi | T2D:Gi | GS | T2D:GS | T2D:PFR | HbA1c | Female | Age | RS | T2D:RS |
|---|---|---|---|---|---|---|---|---|---|---|---|---|---|---|---|---|---|---|---|
| CS from LONG<br>R2: 0.578<br>N = 2526; Obs = 7067 | **-0.57<br>p: 0** | **-0.254<br>p: 0** | **0.206<br>p: 0** | **0.176<br>p: 0** | **-0.135<br>p: 0** | **-0.127<br>p: 0** | **0.098<br>p: 0** | **-0.067<br>p: 0** | **0.039<br>p: 0** | -0.028<br>p: 0.09 | -0.026<br>p: 0.06 | **0.026<br>p: 0.04** | -0.011<br>p: 0.37 | -0.007<br>p: 0.46 | X | | | | |
| CS<br>cv R2: 0.596<br>N = 2526; Obs = 7067 | **-0.582<br>p: 0** | **-0.27<br>p: 0** | **0.189<br>p: 0** | **0.186<br>p: 0** | **-0.131<br>p: 0** | **-0.11<br>p: 0** | **0.098<br>p: 0** | **-0.06<br>p: 0** | **0.038<br>p: 0** | **-0.033<br>p: 0.01** | **-0.027<br>p: 0.01** | | X | -0.005<br>p: 0.54 | X | **0.077<br>p: 0** | **0.06<br>p: 0** | **-0.023<br>p: 0** | -0.008<br>p: 0.25 |
| ND from CS<br>R2: 0.528<br>N = 1904; Obs = 5411 | **-0.624<br>p: 0** | X | **0.224<br>p: 0** | **0.121<br>p: 0** | **-0.154<br>p: 0** | **-0.086<br>p: 0** | X | -0.01<br>p: 0.53 | **0.048<br>p: 0** | X | X | | X | X | X | **0.113<br>p: 0** | **0.059<br>p: 0** | **-0.02<br>p: 0.01** | X |
| T2D from CS<br>R2: 0.51<br>N = 622; Obs = 1656 | **-0.49<br>p: 0** | X | **0.155<br>p: 0** | **0.253<br>p: 0** | **-0.134<br>p: 0** | **-0.131<br>p: 0** | X | **-0.213<br>p: 0** | 0.022<br>p: 0.17 | X | X | | X | X | X | 0.002<br>p: 0.93 | 0.039<br>p: 0.12 | **-0.049<br>p: 0** | X |
| T2D_HBA1C from CS<br>R2: 0.446<br>N = 622; Obs = 1652 | **-0.152<br>p: 0** | X | X | X | **-0.171<br>p: 0** | **-0.196<br>p: 0** | X | **-0.367<br>p: 0** | 0.02<br>p: 0.2 | X | X | | X | X | **0.064<br>p: 0** | 0.001<br>p: 0.99 | 0.013<br>p: 0.64 | **-0.047<br>p: 0** | X |

| | IR | T2D | Gi | Gb | ISRb | ISRi | T2D:IR | BMI | PFR | T2D:ISRi | T2D:Gi | GS | T2D:GS | T2D:PFR | HbA1c | Female | Age | RS | T2D:RS |
|---|---|---|---|---|---|---|---|---|---|---|---|---|---|---|---|---|---|---|---|
| CS from LONG<br>R2: 0.578<br>N = 2526; Obs = 7067 | **-0.053<br>p: 0** | **-0.031<br>p: 0** | **0.019<br>p: 0** | **4.015<br>p: 0** | **-0.05<br>p: 0** | **-0.004<br>p: 0** | **0.009<br>p: 0** | **-0.002<br>p: 0** | **0.038<br>p: 0** | -0.001<br>p: 0.09 | -0.002<br>p: 0.06 | **0.003<br>p: 0.04** | -0.001<br>p: 0.37 | -0.006<br>p: 0.46 | X | | | | |
| CS<br>cv R2: 0.596<br>N = 2526; Obs = 7067 | **-0.054<br>p: 0** | **-0.033<br>p: 0** | **0.017<br>p: 0** | **4.228<br>p: 0** | **-0.049<br>p: 0** | **-0.004<br>p: 0** | **0.009<br>p: 0** | **-0.002<br>p: 0** | **0.036<br>p: 0** | **-0.001<br>p: 0.01** | **-0.002<br>p: 0.01** | | X | -0.005<br>p: 0.54 | X | **0.01<br>p: 0** | **0.001<br>p: 0** | **0<br>p: 0** | 0<br>p: 0.25 |
| ND from CS<br>R2: 0.528<br>N = 1904; Obs = 5411 | **-0.061<br>p: 0** | X | **0.019<br>p: 0** | **3.689<br>p: 0** | **-0.057<br>p: 0** | **-0.003<br>p: 0** | X | 0<br>p: 0.53 | **0.046<br>p: 0** | X | X | | X | X | X | **0.013<br>p: 0** | **0.001<br>p: 0** | **0<br>p: 0.01** | X |
| T2D from CS<br>R2: 0.51<br>N = 622; Obs = 1656 | **-0.045<br>p: 0** | X | **0.013<br>p: 0** | **4.432<br>p: 0** | **-0.047<br>p: 0** | **-0.004<br>p: 0** | X | **-0.004<br>p: 0** | 0.019<br>p: 0.17 | X | X | | X | X | X | 0<br>p: 0.93 | 0.001<br>p: 0.12 | **0<br>p: 0** | X |
| T2D_HBA1C from CS<br>R2: 0.446<br>N = 622; Obs = 1652 | **-0.014<br>p: 0** | X | X | X | **-0.06<br>p: 0** | **-0.006<br>p: 0** | X | **-0.007<br>p: 0** | 0.017<br>p: 0.2 | X | X | | X | X | **108.785<br>p: 0** | 0<br>p: 0.99 | 0<br>p: 0.64 | **0<br>p: 0** | X |

*Figure S4: $R^2$ values, sample sizes, β coefficients, and p values of the final models from the cross-sectional analyses on oral insulin clearance.* β coefficients are standardized in the upper part of the figure, unstandardized in the lower part. Each row is specific for a different analysis: cross-sectional model using determinants from the longitudinal stepwise selection (*CS from LONG*), cross-sectional model from cross-sectional stepwise selection (*CS*), *CS* model estimated only on ND subjects (*ND from CS*), *CS* model estimated only on T2D patients (*T2D from CS*), *CS* model estimated only on T2D patients and replacing Gb and Gi with $HbA_{1c}$ (*T2D_HBA1C from CS*). The columns list the variables present in at least one model. Interval effects are not shown. A blank cell means that the variable was not selected by the stepwise procedure. Both insulin clearance and the continuous determinants other than age, BMI, and Gi were Yeo-Johnson transformed before analysis, so the coefficients do not refer to the original units. A crossed cell means that the variable was not a candidate.

cv $R^2$: cross-validated $R^2$; $R^2$: non-cross-validated $R^2$; N: number of individuals; Obs: number of observations; BMI: body mass index; Female: half the difference between females and males; Gb: fasting glucose; Gi: incremental glucose; GS: β-cell glucose sensitivity; IR: insulin resistance; ISRb: fasting insulin secretion rate; ISRi: incremental insulin secretion rate; ND: non-diabetic; PFR: β-cell potentiation factor ratio; RS: β-cell rate sensitivity; T2D: half the difference between the T2D and ND cohorts; T2D:"xxx": half the difference between the effects of parameter "xxx" in the T2D and ND cohorts, the coefficient of "xxx" itself being the mean of its effects in the two cohorts.

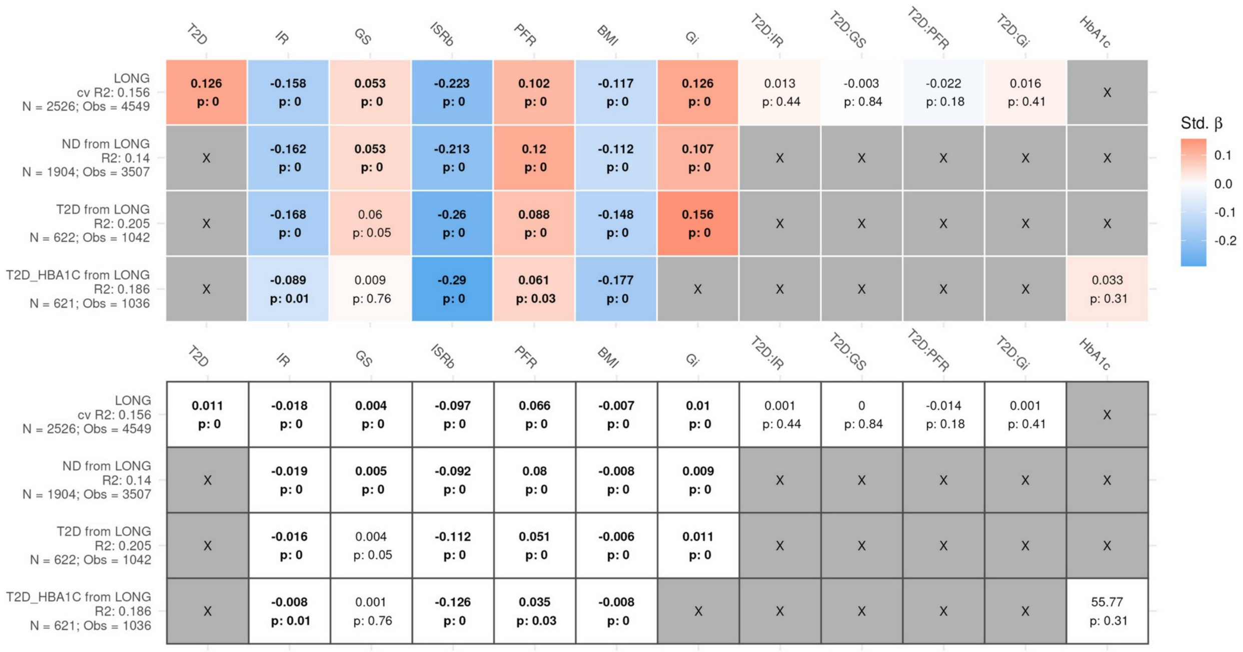

| | T2D | IR | GS | ISRb | PFR | BMI | Gi | T2D:IR | T2D:GS | T2D:PFR | T2D:Gi | HbA1c |
|---|---|---|---|---|---|---|---|---|---|---|---|---|
| LONG<br>cv R2: 0.156<br>N = 2526; Obs = 4549 | **0.126**<br>**p: 0** | **-0.158**<br>**p: 0** | **0.053**<br>**p: 0** | **-0.223**<br>**p: 0** | **0.102**<br>**p: 0** | **-0.117**<br>**p: 0** | **0.126**<br>**p: 0** | 0.013<br>p: 0.44 | -0.003<br>p: 0.84 | -0.022<br>p: 0.18 | 0.016<br>p: 0.41 | X |
| ND from LONG<br>R2: 0.14<br>N = 1904; Obs = 3507 | X | **-0.162**<br>**p: 0** | **0.053**<br>**p: 0** | **-0.213**<br>**p: 0** | **0.12**<br>**p: 0** | **-0.112**<br>**p: 0** | **0.107**<br>**p: 0** | X | X | X | X | X |
| T2D from LONG<br>R2: 0.205<br>N = 622; Obs = 1042 | X | **-0.168**<br>**p: 0** | 0.06<br>p: 0.05 | **-0.26**<br>**p: 0** | **0.088**<br>**p: 0** | **-0.148**<br>**p: 0** | **0.156**<br>**p: 0** | X | X | X | X | X |
| T2D_HBA1C from LONG<br>R2: 0.186<br>N = 621; Obs = 1036 | X | **-0.089**<br>**p: 0.01** | 0.009<br>p: 0.76 | **-0.29**<br>**p: 0** | **0.061**<br>**p: 0.03** | **-0.177**<br>**p: 0** | X | X | X | X | X | 0.033<br>p: 0.31 |



| | T2D | IR | GS | ISRb | PFR | BMI | Gi | T2D:IR | T2D:GS | T2D:PFR | T2D:Gi | HbA1c |
|---|---|---|---|---|---|---|---|---|---|---|---|---|
| LONG<br>cv R2: 0.156<br>N = 2526; Obs = 4549 | **0.011**<br>**p: 0** | **-0.018**<br>**p: 0** | **0.004**<br>**p: 0** | **-0.097**<br>**p: 0** | **0.066**<br>**p: 0** | **-0.007**<br>**p: 0** | **0.01**<br>**p: 0** | 0.001<br>p: 0.44 | 0<br>p: 0.84 | -0.014<br>p: 0.18 | 0.001<br>p: 0.41 | X |
| ND from LONG<br>R2: 0.14<br>N = 1904; Obs = 3507 | X | **-0.019**<br>**p: 0** | **0.005**<br>**p: 0** | **-0.092**<br>**p: 0** | **0.08**<br>**p: 0** | **-0.008**<br>**p: 0** | **0.009**<br>**p: 0** | X | X | X | X | X |
| T2D from LONG<br>R2: 0.205<br>N = 622; Obs = 1042 | X | **-0.016**<br>**p: 0** | 0.004<br>p: 0.05 | **-0.112**<br>**p: 0** | **0.051**<br>**p: 0** | **-0.006**<br>**p: 0** | **0.011**<br>**p: 0** | X | X | X | X | X |
| T2D_HBA1C from LONG<br>R2: 0.186<br>N = 621; Obs = 1036 | X | **-0.008**<br>**p: 0.01** | 0.001<br>p: 0.76 | **-0.126**<br>**p: 0** | **0.035**<br>**p: 0.03** | **-0.008**<br>**p: 0** | X | X | X | X | X | 55.77<br>p: 0.31 |

*Figure S5: $R^2$ values, sample sizes, β coefficients, and p values of the final models from the longitudinal analyses on fasting insulin clearance*. β coefficients are standardized in the upper part of the figure, unstandardized in the lower part. Each row is specific for a different analysis: longitudinal model from longitudinal stepwise selection (*LONG*), *LONG* model estimated only on ND subjects (*ND from LONG*), *LONG* model estimated only on T2D patients (*T2D from LONG*), *LONG* model estimated only on T2D patients and replacing Gb and Gi with $HbA_{1c}$ (*T2D_HBA1C from LONG*). The columns list the variables present in at least one model. Interval effects are not shown. Changes of parameters are denoted by the parameter name alone. Both insulin clearance and the continuous determinants other than age, BMI, and Gi were Yeo-Johnson transformed before analysis, so the coefficients do not refer to the original units. A crossed cell means that the variable was not a candidate.

cv $R^2$: cross-validated $R^2$; $R^2$: non-cross-validated $R^2$; N: number of individuals; Obs: number of observations; BMI: body mass index; Female: half the difference between females and males; Gi: incremental glucose; GS: β-cell glucose sensitivity; IR: insulin resistance; ISRb: fasting insulin secretion rate; ND: non-diabetic; PFR: β-cell potentiation factor ratio; T2D: half the difference between the T2D and ND cohorts; T2D:"xxx": half the difference between the effects of parameter "xxx" in the T2D and ND cohorts, the coefficient of "xxx" itself being the mean of its effects in the two cohorts.

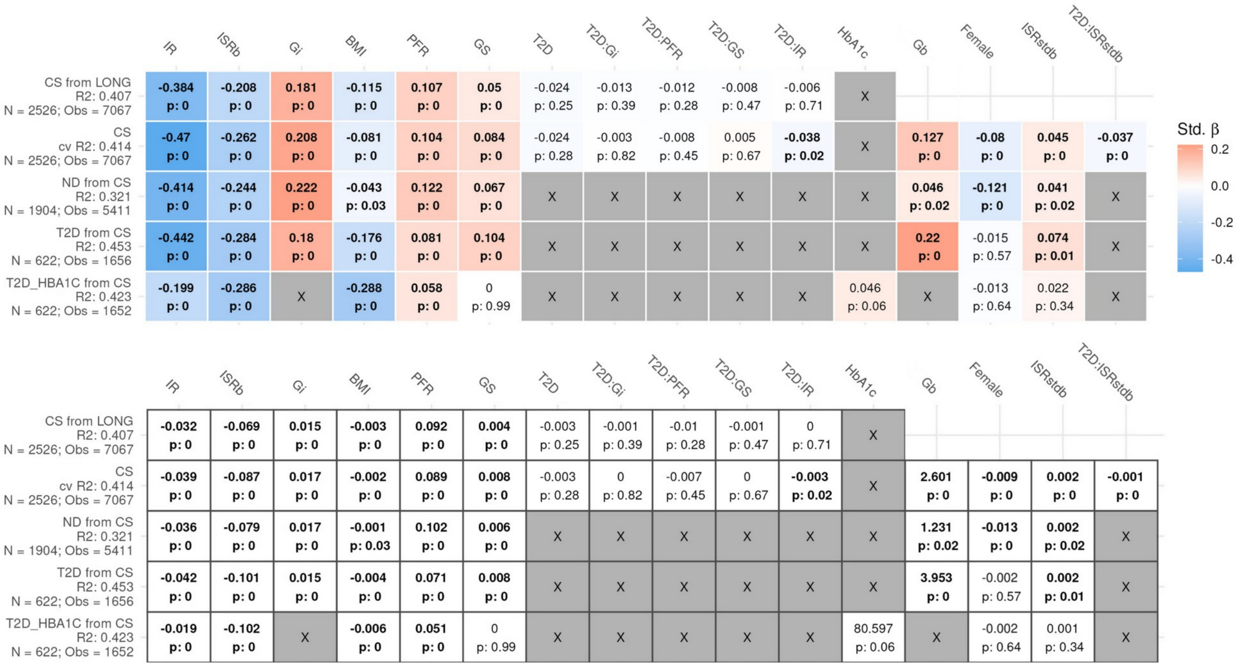

| | IR | ISRb | Gi | BMI | PFR | GS | T2D | T2D:Gi | T2D:PFR | T2D:GS | T2D:IR | HbA1c | Gb | Female | ISRstdb | T2D:ISRstdb |
|---|---|---|---|---|---|---|---|---|---|---|---|---|---|---|---|---|
| CS from LONG<br>R2: 0.407<br>N = 2526; Obs = 7067 | **-0.384<br>p: 0** | **-0.208<br>p: 0** | **0.181<br>p: 0** | **-0.115<br>p: 0** | **0.107<br>p: 0** | **0.05<br>p: 0** | -0.024<br>p: 0.25 | -0.013<br>p: 0.39 | -0.012<br>p: 0.28 | -0.008<br>p: 0.47 | -0.006<br>p: 0.71 | X | | | | |
| CS<br>cv R2: 0.414<br>N = 2526; Obs = 7067 | **-0.47<br>p: 0** | **-0.262<br>p: 0** | **0.208<br>p: 0** | **-0.081<br>p: 0** | **0.104<br>p: 0** | **0.084<br>p: 0** | -0.024<br>p: 0.28 | -0.003<br>p: 0.82 | -0.008<br>p: 0.45 | 0.005<br>p: 0.67 | **-0.038<br>p: 0.02** | X | **0.127<br>p: 0** | **-0.08<br>p: 0** | **0.045<br>p: 0** | **-0.037<br>p: 0** |
| ND from CS<br>R2: 0.321<br>N = 1904; Obs = 5411 | **-0.414<br>p: 0** | **-0.244<br>p: 0** | **0.222<br>p: 0** | **-0.043<br>p: 0.03** | **0.122<br>p: 0** | **0.067<br>p: 0** | X | X | X | X | X | X | **0.046<br>p: 0.02** | **-0.121<br>p: 0** | **0.041<br>p: 0.02** | X |
| T2D from CS<br>R2: 0.453<br>N = 622; Obs = 1656 | **-0.442<br>p: 0** | **-0.284<br>p: 0** | **0.18<br>p: 0** | **-0.176<br>p: 0** | **0.081<br>p: 0** | **0.104<br>p: 0** | X | X | X | X | X | X | **0.22<br>p: 0** | -0.015<br>p: 0.57 | **0.074<br>p: 0.01** | X |
| T2D_HBA1C from CS<br>R2: 0.423<br>N = 622; Obs = 1652 | **-0.199<br>p: 0** | **-0.286<br>p: 0** | X | **-0.288<br>p: 0** | **0.058<br>p: 0** | 0<br>p: 0.99 | X | X | X | X | X | 0.046<br>p: 0.06 | X | -0.013<br>p: 0.64 | 0.022<br>p: 0.34 | X |



| | IR | ISRb | Gi | BMI | PFR | GS | T2D | T2D:Gi | T2D:PFR | T2D:GS | T2D:IR | HbA1c | Gb | Female | ISRstdb | T2D:ISRstdb |
|---|---|---|---|---|---|---|---|---|---|---|---|---|---|---|---|---|
| CS from LONG<br>R2: 0.407<br>N = 2526; Obs = 7067 | **-0.032<br>p: 0** | **-0.069<br>p: 0** | **0.015<br>p: 0** | **-0.003<br>p: 0** | **0.092<br>p: 0** | **0.004<br>p: 0** | -0.003<br>p: 0.25 | -0.001<br>p: 0.39 | -0.01<br>p: 0.28 | -0.001<br>p: 0.47 | 0<br>p: 0.71 | X | | | | |
| CS<br>cv R2: 0.414<br>N = 2526; Obs = 7067 | **-0.039<br>p: 0** | **-0.087<br>p: 0** | **0.017<br>p: 0** | **-0.002<br>p: 0** | **0.089<br>p: 0** | **0.008<br>p: 0** | -0.003<br>p: 0.28 | 0<br>p: 0.82 | -0.007<br>p: 0.45 | 0<br>p: 0.67 | **-0.003<br>p: 0.02** | X | **2.601<br>p: 0** | **-0.009<br>p: 0** | **0.002<br>p: 0** | **-0.001<br>p: 0** |
| ND from CS<br>R2: 0.321<br>N = 1904; Obs = 5411 | **-0.036<br>p: 0** | **-0.079<br>p: 0** | **0.017<br>p: 0** | **-0.001<br>p: 0.03** | **0.102<br>p: 0** | **0.006<br>p: 0** | X | X | X | X | X | X | **1.231<br>p: 0.02** | **-0.013<br>p: 0** | **0.002<br>p: 0.02** | X |
| T2D from CS<br>R2: 0.453<br>N = 622; Obs = 1656 | **-0.042<br>p: 0** | **-0.101<br>p: 0** | **0.015<br>p: 0** | **-0.004<br>p: 0** | **0.071<br>p: 0** | **0.008<br>p: 0** | X | X | X | X | X | X | **3.953<br>p: 0** | -0.002<br>p: 0.57 | **0.002<br>p: 0.01** | X |
| T2D_HBA1C from CS<br>R2: 0.423<br>N = 622; Obs = 1652 | **-0.019<br>p: 0** | **-0.102<br>p: 0** | X | **-0.006<br>p: 0** | **0.051<br>p: 0** | 0<br>p: 0.99 | X | X | X | X | X | 80.597<br>p: 0.06 | X | -0.002<br>p: 0.64 | 0.001<br>p: 0.34 | X |

*Figure S6: $R^2$ values, sample sizes, β coefficients, and p values of the final models from the cross-sectional analyses on fasting insulin clearance.* β coefficients are standardized in the upper part of the figure, unstandardized in the lower part. Each row is specific for a different analysis: cross-sectional model using determinants from the longitudinal stepwise selection (*CS from LONG*), cross-sectional model from cross-sectional stepwise selection (*CS*), *CS* model estimated only on ND subjects (*ND from CS*), *CS* model estimated only on T2D patients (*T2D from CS*), *CS* model estimated only on T2D patients and replacing Gb and Gi with $HbA_{1c}$ (*T2D_HBA1C from CS*). The columns list the variables present in at least one model. Visit effects are not shown. Both insulin clearance and the continuous determinants other than age, BMI, and Gi were Yeo-Johnson transformed before analysis, so the coefficients do not refer to the original units. A crossed cell means that the variable was not a candidate.

cv $R^2$: cross-validated $R^2$; $R^2$: non-cross-validated $R^2$; N: number of individuals; Obs: number of observations; BMI: body mass index; Female: half the difference between females and males; Gb: fasting glucose; Gi: incremental glucose; GS: β-cell glucose sensitivity; IR: insulin resistance; ISRb: fasting insulin secretion rate; ISRstdb: standardized insulin secretion rate at fasting; ND: non-diabetic; PFR: β-cell potentiation factor ratio; T2D: half the difference between the T2D and ND cohorts; T2D:"xxx": half the difference between the effects of parameter "xxx" in the T2D and ND cohorts, the coefficient of "xxx" itself being the mean of its effects in the two cohorts.
